# Resting State Bipolar EEG Power Predicts Accelerated Brain Aging in Alcohol Use Disorder

**DOI:** 10.64898/2026.11.30.26369306

**Authors:** Chella Kamarajan, David B. Chorlian, Ashwini K. Pandey, Jacquelyn L. Meyers, Gayathri Pandey, Sivan Kinreich, Arjun Bingly, Stacey Saenz deViteri, Christos Chatzinakos, Zoe E. Neale, Peter B. Barr, Jian Zhang, Weipeng Kuang, Henri Garrison-Desany, COGA Consortium, Bernice Porjesz

## Abstract

Brain age is a novel measure for characterizing neurocognitive health and decline in various psychiatric and neurological disorders. Although there is literature suggesting premature aging of the brain in individuals with alcohol use disorder (AUD), studies directly examining brain age in AUD are rare, especially using electrophysiological measures. To address this research gap, we applied an XGBoost regression model to estimate brain age and brain age gap (predicted brain age minus actual age) using resting EEG power derived from 24 bipolar channels across nine frequency bands. The EEG data consisted of 17,159 assessments, collected from 7,861 participants (ages 12-60 years; 52.11% females), of which 8,910 (51.93%) were assessed from individuals with a lifetime diagnosis of DSM-5 AUD (testing data) and the remaining 8,249 (48.07%) belonged to control participants who did not have a lifetime diagnosis of AUD. Findings revealed that AUD individuals showed accelerated brain age, with an increase of 17.96 years in brain age relative to their actual age. Interestingly, this accelerated brain aging in the AUD group, although observed from age 12 through age 60, was more pronounced in younger age groups and gradually diminished in the older age groups. Further, brain age measures showed significant correlations with family history density as well as with symptom counts of alcohol, cannabis, and cocaine, especially in the full sample. Furthermore, correlational analysis revealed potentiated effects of personal and family history of AUD on brain age measures, especially in younger age groups. These findings suggest that individuals with a lifetime history of AUD, potentiated or contributed to by their family history of AUD, manifest accelerated brain aging, with a larger impact on younger age groups, leading to cognitive impairments and compromised brain health. Brain age may serve as a useful measure for detecting neurocognitive decline due to alcohol misuse.

## 1. Introduction

Brain age is a novel measure representing one’s estimated age, using brain structural/functional measures relative to the actual chronological age, and it can serve as a useful biomarker of brain health (Gaser et al., 2013; Franke & Gaser, 2019; Seitz-Holland et al., 2024; Zhang et al., 2025). Brain age gap (BAG), the quantitative difference between the predicted brain age and the actual age, has also been termed brain age delta (BAD), brain-predicted age difference (Brain-PAD), and brain age gap estimation (BrainAGE) (Sone & Beheshti, 2022). A positive BAG indicates accelerated brain aging, while a negative gap suggests slower aging compared to other individuals in the sample (Franke & Gaser, 2019). BAG has been successfully used to determine cognitive functioning (James H Cole et al., 2019; J. H. Cole et al., 2019; Smith et al., 2019) as well as decline/lag in various clinical populations (Cole & Franke, 2017; Liem et al., 2017; Franke & Gaser, 2019; Seitz-Holland et al., 2024; Zhang et al., 2025). While most of the brain age studies used structural and functional brain imaging (sMRI and fMRI) (e.g., Zhao et al., 2019; Yang et al., 2023; Seitz-Holland et al., 2024) relatively fewer studies have utilized neurophysiological measures of brain function such as electroencephalogram (EEG), magnetoencephalogram (MEG), and event-related potentials/oscillations (ERP/ERO) (Al Zoubi et al., 2018; Kaushik et al., 2019; Vandenbosch et al., 2019; Engemann et al., 2022; Hembara & Vakorin, 2022; Khayretdinova et al., 2022; Kounios et al., 2024). Some of these studies have noted that age prediction from low-cost EEG recordings is comparable in accuracy to that obtained with MRI data (Vandenbosch et al., 2019). Since EEG directly measures the electrical potentials generated by neuronal populations and offers an unparalleled temporal resolution on the millisecond scale (Kamarajan & Porjesz, 2015; Walla, 2025), it is most valuable to examine neurocognitive processes that occur in the ranges of 10s and 100s of milliseconds. Therefore, EEG measures can also be a valuable tool to estimate brain age across different clinical conditions, including substance use disorders (SUD) (Al Zoubi et al., 2018).

It is well-established that individuals with SUD manifest significant cognitive impairment (Vik et al., 2004; Bruijnen et al., 2019; Ramey & Regier, 2019), and recent studies have reported that individuals with SUD have also manifested an accelerated brain age (Linli et al., 2022; Beheshti, 2023; Scheffler et al., 2024). In particular, individuals with alcohol use disorder (AUD) often manifest aberrations in both structural and functional brain measures (Nutt, 1999; Rao & Topiwala, 2020). However, few studies have examined brain age in individuals with AUD (Scheffler et al., 2024; Cinaroglu et al., 2025; Kamarajan et al., 2025), and no EEG studies have investigated brain age in AUD. Further, it is less clear from the available reports whether brain age is associated with other related measures, such as family history of AUD and symptoms of other SUDs. Therefore, there is an imminent need for studies to examine brain age in individuals with a history of AUD using EEG measures and also to find associations between brain age measures and several related clinical measures. Further, because EEG measures derived from bipolar channels reflect differences in electrical activity between two nearby electrodes and are less affected by volume conduction in scalp-recorded data (Nunez et al., 1997), the current study uses resting-state EEG spectral power derived from bipolar channels.

Earlier studies indicated that chronic alcohol consumption led to “premature aging” (Ryan & Butters, 1980; Leber & Parsons, 1982), especially in males (Noonberg et al., 1985). According to this hypothesis, individuals with AUD manifest atrophic changes in their brains (Zahr, 2024), which resemble those of age-related brain changes in older individuals (Bjork et al., 2003; Zahr, 2024). Notably, Pfefferbaum et al. (1992) reported pronounced volume loss in both gray and white matter, along with increased cerebrospinal fluid (CSF) volume, in individuals with chronic AUD after correcting for chronological age. Specifically, the volume loss was found to be more pronounced in the frontal cortices and hippocampal regions (Kril & Halliday, 1999; Pandey et al., 2018; Rao & Topiwala, 2020). Similar to volumetric changes, individuals with AUD have been shown to have thinner cortices across widespread areas of the brain (Dai et al., 2023). A recent review of large-scale neuroimaging studies revealed that both low-to-moderate consumption and heavy consumption of alcohol were associated with smaller volume and cortical thickness in frontal, temporal, and parietal cortices, coupled with volume reductions in the insula, cingulate, and subcortical structures (Karoly et al., 2024). These structural changes in AUD individuals often lead to neurocognitive deficits (Oscar-Berman & Marinkovic, 2007), such as poor executive functioning (Noel et al., 2012; Maharjan et al., 2022) and impaired memory (Noel et al., 2012; Fama et al., 2021). Evidence suggests a predominant impairment of prefrontal cortices and hippocampal regions that underlie these functional deficits in AUD individuals (Liu et al., 2017; Stephan et al., 2017; Pandey et al., 2018). Further, accumulating evidence suggests that age-related cognitive decline was accelerated in individuals with AUD (Pfefferbaum et al., 1992; Kurihara et al., 2023). Thus, chronic alcohol use can accelerate neurodegeneration, leading to increased risk for premature aging, cognitive decline, and dementia (Buhler & Mann, 2011; Wang et al., 2023; Zahr, 2024).

Brain age measures are typically calculated by first modeling the relationship between selected brain measurements and chronological age within a healthy (or control) sample to establish a baseline (Seitz-Holland et al., 2024). Researchers then apply this trained predictive model, typically using a machine learning technique, to the sample of interest (usually the clinical group) to predict brain age at the individual level (Seitz-Holland et al., 2024). Brain age has been predominantly estimated using machine learning models. Specifically, a growing number of recent studies also utilize the popular and efficient ensemble algorithm, XGBoost (Chen & Guestrin, 2016), due to its superior predictive power and performance over other machine learning techniques (de Lange et al., 2022; Linli et al., 2022; Yang et al., 2023; Fan et al., 2025; Zhou et al., 2025). Since AUD remains a leading contributor to preventable and premature mortality in the United States (Garcia et al., 2024) and worldwide (World Health Organization, 2024), elucidation of brain age profiles in individuals with a history of AUD may provide a better understanding of and treatment for AUD. Therefore, this study attempts to estimate brain age in individuals with a lifetime diagnosis of AUD, compared with a group of healthy individuals without a history of AUD, following the methodology of Rutherford et al. (2022). The hypotheses of the study included the following: (a) individuals with a history of AUD would manifest accelerated brain age compared to control individuals without AUD; (b) brain age measures would be associated with different clinical measures of SUD; and (c) the association of brain age with family history density (FHD) of AUD as well as with AUD symptoms would vary across different age groups. It was expected that the findings of the study would help improve our understanding of the impact of lifetime history of AUD on brain age, as well as the association of brain age with other behavioral and clinical variables.

## 2. Methods

### 2.1. Participants

Demographic and clinical characteristics of the sample are shown in **Table 1**. The sample was drawn from the Collaborative Study on the Genetics of Alcoholism (COGA), which is a multi-site, interdisciplinary study focused on families densely affected with AUD, other SUDs, and neuropsychiatric conditions, compared to the general population. Detailed descriptions of COGA data and findings are available in our recent publications (Dick et al., 2023; Johnson et al., 2023; Meyers et al., 2023). The data for the current study were derived from 7,861 participants who had 17,159 EEG assessments, of which 3,509 individuals had multiple assessments (N=12,807), and the remaining 4,352 individuals had single assessments. The EEG dataset was divided into a training set of 8,249 (48.07%) assessments from 3,656 (46.51%) individuals without any lifetime diagnosis of AUD (CTL group), and a testing set of 8,910 (51.93%) assessments from 4,205 (53.49%) individuals with a lifetime AUD diagnosis (AUD group). The distribution of the sample in CTL and AUD groups across different ages is shown in **Fig. 1**. The CTL group included 3,268 (39.62%) assessments from 1,385 (37.88%) males and 4,981 (60.38%) assessments from 2,271 (62.12%) females, and the ALC group included 4,948 (55.53%) assessments from 2,415 (57.43%) males and 3,961 (44.46%) assessments from 1,789 (42.54%) females. The racial composition of the data was as follows: (i) white or European ancestry: 4,778 (57.92%) assessments and 2,190 (59.90%) participants in the CTL group, and 5,925 (66.50%) assessments and 2,945 (70.04%) in the AUC group; (ii) black or African ancestry: 2,895 (35.10%) assessments and 1,240 (33.92%) participants in the CTL group, and 2,340 assessments (26.26%) and 1,049 (24.95%) participants in the ALC group; and other races: 505 (6.12%) assessments and 193 (5.28%) participants in the CTL group, and 598 (6.71%) assessments and 191 (4.54%) participants in the AUD group. The mean Family history density (FHD), the proportion of relatives with a lifetime DSM-5 AUD diagnosis, was 0.43 (SD=0.22) in the CTL group and 0.55 (SD=0.21) in the AUD group. Further, the mean and SD values of maximum symptom counts of symptoms related to different substance use categories were as follows: (i) alcohol: 0.37 (0.54) for the CTL group and 5.02 (2.97) for the AUD group; (ii) tobacco: 3.80 (0.83) for the CTL group and 4.10 (0.92) for the AUD group; (iii) cannabis: 0.80 (1.81) for the CTL group and 3.08 (3.29) for the AUD group; (iv) cocaine: 0.11 (0.90) for the CTL group and 1.53 (3.32) for the AUD group; (v) opioids: 0.07 (0.74) for the CTL group and 0.76 (2.40) for the AUD group; (vi) other stimulants: 0.07 (0.72) for the CTL group and 0.74 (2.27) for the AUD group; and (vii) sedatives: 0.02 (0.34) for the CTL group and 0.44 (1.65) for the AUD group. However, individuals with major neurological (e.g., stroke) and psychiatric disorders (e.g., psychosis) were excluded from the EEG assessments.

**Fig. 1.**
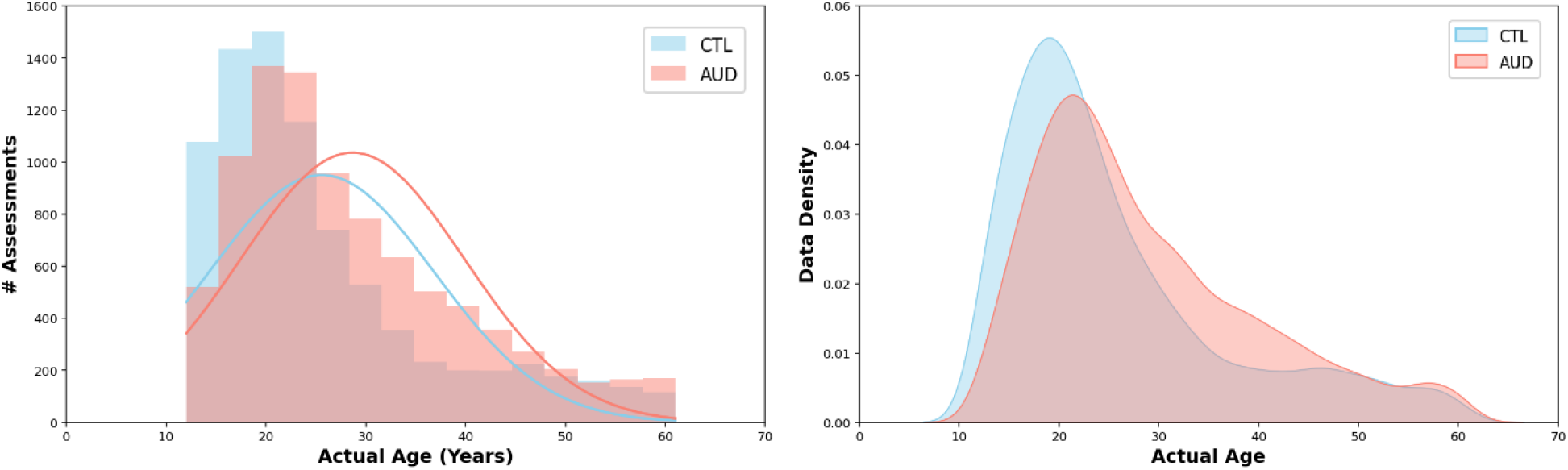
Distribution of Age across the CTL (N=8,249) and AUD (N=8,910) groups. The data represent EEG assessments (N=17,159) from 7,861 COGA participants.

**Table 1:** Demographic and clinical characteristics (FHD and SUD symptoms) of 7,861 participants with 17,159 EEG recordings. The values are shown for the training set, which consisted of individuals without a history of AUD diagnosis (CTL group), and the testing set, which comprised participants with a lifetime AUD diagnosis (AUD group). The number of assessments (Na) and the number of participants (Np) are shown in some categories.

| **Variable** | **Measure** | **Training Data (CTL)** | **Testing Data (AUD)** |
|---|---|---|---|
| **Sample Size** | Na (%) \| Np (%) | 8249 (48.07) \| 3656 (46.51) | 8910 (51.93) \| 4205 (53.49) |
| **Age – Mean** | Mean (SD) | 25.56 (11.30) | 28.67 (11.20) |
| **Age – Range** | Min – Max | 12.00 – 60.99 | 12.00 (60.99) |
| **Sex – Male** | Na (%) \| Np (%) | 3268 (39.62) \| 1385 (37.88) | 4948 (55.53) \| 2415 (57.43) |
| **Sex – Female** | Na (%) \| Np (%) | 4981 (60.38) \| 2271 (62.12) | 3961 (44.46) \| 1789 (42.54) |
| **Race – White** | Na (%) \| Np (%) | 4778 (57.92) \| 2190 (59.90) | 5925 (66.50) \| 2945 (70.04) |
| **Race – Black** | Na (%) \| Np (%) | 2895 (35.10) \| 1240 (33.92) | 2340 (26.26) \| 1049 (24.95) |
| **Race – Other** | Na (%) \| Np (%) | 505 (6.12) \| 193 (5.28) | 598 (6.71) \| 191 (4.54) |
| **FHD\*** | Mean (SD) | 0.43 (0.22) | 0.55 (0.21) |
| **Alcohol Sx<sup>#</sup>** | Mean (SD) | 0.37 (0.54) | 5.02 (2.97) |
| **Tobacco Sx<sup>#</sup>** | Mean (SD) | 3.80 (0.83) | 4.10 (0.92) |
| **Cannabis Sx<sup>#</sup>** | Mean (SD) | 0.80 (1.81) | 3.08 (3.29) |
| **Cocaine Sx<sup>#</sup>** | Mean (SD) | 0.11 (0.90) | 1.53 (3.32) |
| **Opioids Sx<sup>#</sup>** | Mean (SD) | 0.07 (0.74) | 0.76 (2.40) |
| **Stimulants Sx<sup>#</sup>** | Mean (SD) | 0.07 (0.72) | 0.74 (2.27) |
| **Sedatives Sx<sup>#</sup>** | Mean (SD) | 0.02 (0.34) | 0.44 (1.65) |

Na – Number of assessments; Np – Number of participants; SD – Standard Deviation; Sx – Symptoms
\* FHD represents the family history density calculated as a proportion of relatives with an AUD diagnosis
<sup>#</sup> The symptom counts (Sx) represent the maximum number of DSM-5 SUD symptoms during lifetime

The original probands of the COGA study, hailing from high-density AUD families, were recruited at inpatient and outpatient treatment facilities through six participating sites: State University of New York Downstate Medical Center, University of Connecticut Health Science Center, Indiana University School of Medicine, University of Iowa College of Medicine, University of California School of Medicine, and Washington University School of Medicine. The descendants of the probands were followed up in later waves of the COGA study, including the prospective and lifespan studies. Recruitment and assessment procedures of the COGA study, including a clinical interview, neurophysiological assessments, and DNA collection, have been described previously (Begleiter et al., 1995; Dick et al., 2023; Meyers et al., 2023). Participants were administered the Semi-Structured Assessment for the Genetics of Alcoholism (SSAGA), a polydiagnostic interview schedule to collect symptoms and diagnoses of different psychiatric and substance use disorders (Bucholz et al., 1994; Hesselbrock et al., 1999). Individuals below the age of 18 were administered a child-adolescent version of the SSAGA. Family history density (FHD) was calculated for each participant based on the method described in our previous study (Pandey et al., 2020). The data collection procedures were identical at all sites (Begleiter et al., 1995). The institutional review board at each site approved the study.

### 2.2. EEG Recording and Processing

Details on the EEG collection and analysis are available in our previous publications (Rangaswamy et al., 2002; Tang et al., 2007; Meyers et al., 2017). Before the actual recording of EEG data, participants were asked to abstain from alcohol for a minimum of 5 days. Individuals were excluded from the recording if they reported any of the following: (1) recent alcohol use in the past 5 days (i.e., positive breath-analyzer test); (2) hepatic encephalopathy/cirrhosis of the liver; (3) significant history of head injury, seizures or neurosurgery; (4) uncorrected sensory deficits; (5) taking medication known to influence brain functioning; and (6) other acute/chronic medical/neurological illnesses that affect brain function (multiple sclerosis, meningitis, encephalitis, neurodegenerative diseases, stroke, traumatic brain injury, brain tumor, etc.).

Participants were seated comfortably in a dimly lit, sound-attenuated, temperature-regulated booth (Industrial Acoustics, Bronx, NY, USA). EEG was recorded during the awake, eyes-closed resting state for 4.25 minutes, either using a MASSCOMP 5550 system (Concurrent Computer Corporation, Duluth, GA, USA) at the sampling rate of 256 Hz with bandpass between 0.02–50 Hz or using a Neuroscan system (Version 4.1 and 4.2) (Compumedics Limited, Charlotte, NC, USA) at a sampling rate of either 500 Hz or 512 Hz with bandpass between 0.02–100.0 Hz. EEG signals were recorded using an electrode cap (Electro-Cap International, Eaton, OH, USA) with either 21, 32, or 64 electrodes based on the 10–20 and extended international systems (Jasper, 1958; American Electroencephalographic Society, 1994; Nuwer et al., 1998). Either the EPA-2 (Sensorium, Inc., Charlotte, Vermont, USA) or the Neuroscan amplifiers (Compumedics Neuroscan, Charlotte, North Carolina, USA) were used to boost signal strength by 10,000 times. The reference and ground electrodes were placed on the tip of the nose and the forehead, respectively. Electrooculogram (EOG) was recorded with a supraorbital vertical electrode and a horizontal electrode on the external canthus of the left eye. Electrode impedances were maintained below 5 kΩ. The same EEG acquisition protocol was used across all six collection sites of COGA (Begleiter et al., 1995; Kuperman et al., 1995).

Data cleaning and processing of EEG signals are described in the recent publication by Chorlian et al. (2026a). The EEG data were recorded from scalp electrodes during the eyes-closed resting state for about 256 seconds. The raw data were wavelet-filtered and reconstructed to remove very high and low frequencies (Strang & Nguyen, 1996). The *s12 wavelet* was used to perform a six-level analysis, and the output signal was reconstructed with levels d6–d3, roughly equivalent to applying a bandpass filter with a range of 2–64 Hz to the data (Chorlian et al., 2007). Artifacts due to blinks and eye movements were removed using a subspace removal method by eliminating a portion of the data from the scalp channels that correlated with the eye channels. Any of the one-second segments that exceeded the threshold of ±100 μV were excluded from the analysis. Subject data without at least 129 usable segments were also rejected. For the current study, we used 17 of 19 scalp electrodes for deriving 24 bipolar channels (namely, C3-P3, C4-P4, CZ-C3, CZ-C4, CZ-PZ, F3-C3, F3-FZ, F4-C4, F7-F3, F7-T7, F8-F4, F8-T8, FZ-CZ, FZ-F4, P3-O1, P4-O2, P7-P3, P8-P4, PZ-P3, PZ-P4, T7-C3, T7-P7, T8-C4, T8-P8) by subtracting the amplitude between two signals [**Fig. 2**]. EEG spectral power on the bipolar channels (12 horizontal and 12 vertical) was computed from 254 overlapping 2-second epochs using the Fast Fourier Transform (FFT) method (Cooley & Tukey, 1965). After windowing effects were minimized by applying a Hamming window (Hamming, 1983), the resulting spectral densities, sampled at 0.5 Hz intervals, were aggregated into bands, divided by the bandwidth, and then averaged across epochs. Spectral power was computed for nine frequency bands, namely, delta (1-3 Hz), theta1 or low-theta (3-5 Hz), theta2 or high-theta (5-7 Hz), alpha1 or low-alpha (7-9 Hz), alpha2 or high-alpha (9-12 Hz), beta1 or low-beta (12-16 Hz), beta2 or mid-beta (16-20 Hz), beta3 or high-beta (20-28 Hz), and gamma (29-45 Hz). We used bipolar data rather than monopolar data in order to reduce volume conduction effects and improve spatial resolution of electrical sources (Ingber & Nunez, 1995; Nunez et al., 1997).

**Fig. 2.**
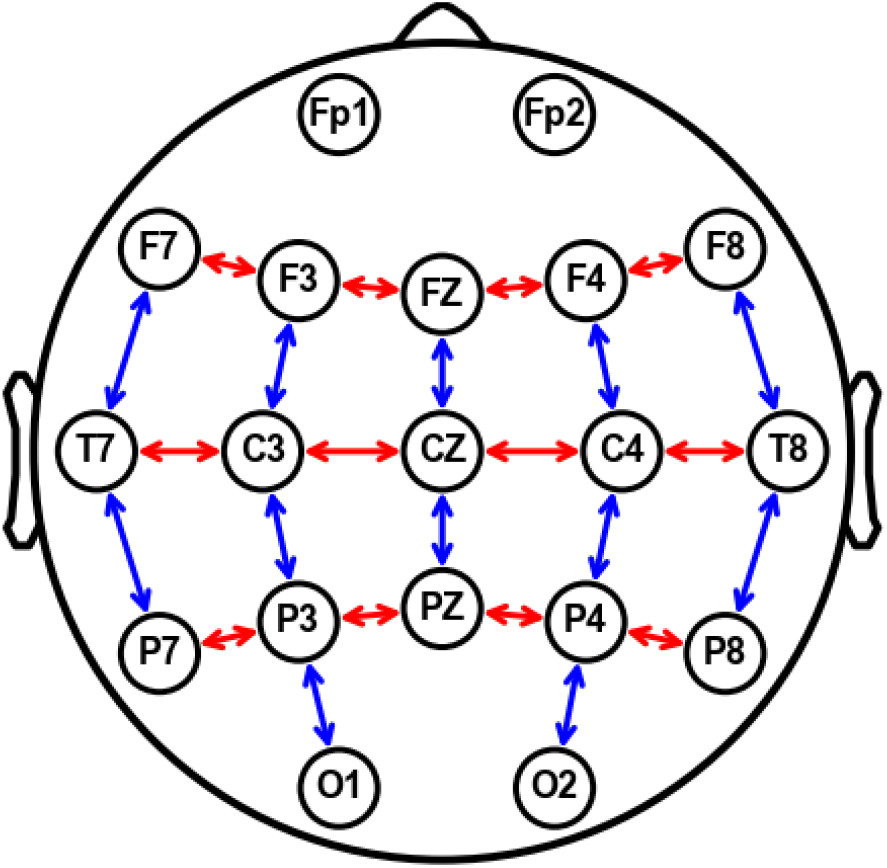
EEG montage showing 19 scalp electrodes and 24 bipolar channels used in the current study. There are 12 horizontal/transversal (red arrows), 12 vertical/longitudinal (blue arrows), 11 left-sided, 11 right-sided, and 2 central bipolar channels.

### 2.3. Brain Age Estimation

Brain age was estimated using the *XGBoost* algorithm (Chen & Guestrin, 2016), as most studies on brain age (de Lange et al., 2019; de Lange et al., 2020; Richard et al., 2020; Anaturk et al., 2021; Beck et al., 2021; Voldsbekk et al., 2021; Ettling et al., 2023) have used this method. In the current study, we have implemented the native XGBoost (Chen & Guestrin, 2016) and Scikit-learn (Pedregosa et al., 2011) to estimate brain age prediction, as done in a few recent studies (Sinha & Raamana, 2023; Yi et al., 2023; Fan et al., 2025; Zhou et al., 2025). The details of the algorithm and age-bias correction procedure in brain age estimation are provided in de Lange et al. (2022). As mentioned in the previous section, 216 EEG features (24 bipolar channels and 9 frequency bands) as predictors, with actual chronological age as the response (outcome) variable, were used in the XGBoost regression model. We trained the prediction model on data from the CTL group and tested it on data from the AUD group, following methods used in previous studies estimating brain age in clinical groups (see Seitz-Holland et al. (2024) for a review).

While training the model, the values of the predictor variables (i.e., spectral power features) were scaled using the *robust scaler* (Baecker et al., 2021) from the *scikit-learn* library (Pedregosa et al., 2011), which removes the median and scales the data according to the quantile range (de Lange et al., 2022). Hyperparameter tuning was implemented to determine the optimal model parameters for use in the training phase, building on previous work (de Lange et al., 2022). We tuned the model parameters using an inner 3-fold and outer 5-fold cross-validation procedure, following de Lange et al. (2022). The *SearchTerm* space parameters in the model were: *max_depth* = range(1, 11, 2), *learning_rate* = [0.001, 0.01, 0.1, 0.2], and *n_estimators* = range(50, 400, 50). The best parameters as identified by the model were: *max_depth* = 5, *learning_rate* = 0.1, *n_estimators* = 300. Previous work reported that brain ages predicted by the regression models were found to be overestimated in younger individuals and underestimated in older individuals. Therefore, a bias-correction method was recommended to correct the initially predicted brain age values (de Lange & Cole, 2020; de Lange et al., 2022). Therefore, in the current study, we have employed this correction procedure to correct the inherent bias in brain age prediction. According to this procedure, a bias correction is applied to the initial predictions by first fitting *Y = α × Ω + β*, where Y is the modeled predicted age as a function of chronological age (Ω), and α and β represent the slope and intercept (de Lange et al., 2022). The derived values of α and β are then used to correct the predicted age with *Corrected Predicted Age = Predicted Age + [Ω − (α × Ω + β)].* We also computed the brain age gap, a measure of the lag or difference between chronological age and predicted brain age (de Lange et al., 2022; Valdes-Hernandez et al., 2023), based on the corrected brain age. The model performance was measured using the correlation coefficient (r), R-squared (R^2^), Mean Absolute Error (MAE), and Root Mean Squared Error (RMSE). RMSE is computed as the square root of the average squared errors. R^2^ measures the regression’s predictive power by how much variation it explains; therefore, a higher R2 indicates better performance. MAE is the average absolute value of the residuals, and a lower MAE indicates better performance. Similarly, a higher RMSE indicates lower performance. Together, MAE and RMSE help estimate error variation across a set of predictions. RMSE is usually larger than or equal to MAE, and the difference between the two measures reflects the magnitude of variance in individual errors in the sample. In the current study, the mean and standard deviation (SD) of RMSE, MAE, and R^2^ are 7.330 (0.223), 5.263 (0.265), and 0.574 (0.012), respectively. Finally, the feature importance, which identifies the important variables and their level of contribution to the prediction, was extracted using SHAP (Shapley Additive Explanations) (Contributors of SHAP package, 2025). SHAP is based on a game theory approach proposed by Shapley (Shapley, 1953) to extract feature importance in a machine learning model (Lundberg & Lee, 2017). SHAP values for the significant variables that contributed to the prediction model were also plotted for visualization.

### 2.4. Visualization and Statistical Analysis

All graphical visualizations and statistical analyses were performed in Python (version 3.13.9) using Anaconda Navigator (version 2.7.0). The visualizations included scatter and bar plots of brain age measures, bar and violin plots of the top 20 features based on SHAP values, and a correlation matrix of age variables with demographic and clinical variables, as shown in the Results section below. Statistical analyses comparing the top 20 features between the AUD and control groups, as well as correlations across brain age measures and demographic and clinical variables, were performed using the *Pandas*, *NumPy*, and *SciPy* packages. The sample containing ages 12-60 years was divided into six age groups for comparisons: (i) adolescents (ages 12-15 years), (ii) emerging young adults (ages 16-20 years), (iii) early young adults (ages 21-30 years), (iv) later young adults (31-40 years), (v) early midlife (41-50 years), and (vi) later midlife (51-60 years).

## 3. Results

### 3.1. Brain Age Differences between the Control and AUD Groups

The distribution of brain age and brain age gap between the AUD group and control group is shown in **Fig. 3**. The data points of brain age and brain age gap against actual age were distributed across both sides of the reference line in the control group, while the majority of the data points were above the reference line in the AUD group, suggesting that individuals with AUD manifest higher brain age and brain age gap relative to the non-AUD control participants. Notably, brain age and brain age gap were higher in AUD individuals than in controls across age 60, although these differences were more pronounced at younger ages than at older ages. The density of data points across actual age and brain age or brain age gap in 3-D bar plots can be seen in **Fig. 1S** (in Supplementary Materials). The density resembled the sample distribution shown in **Fig. 1**.

**Figure 3.**
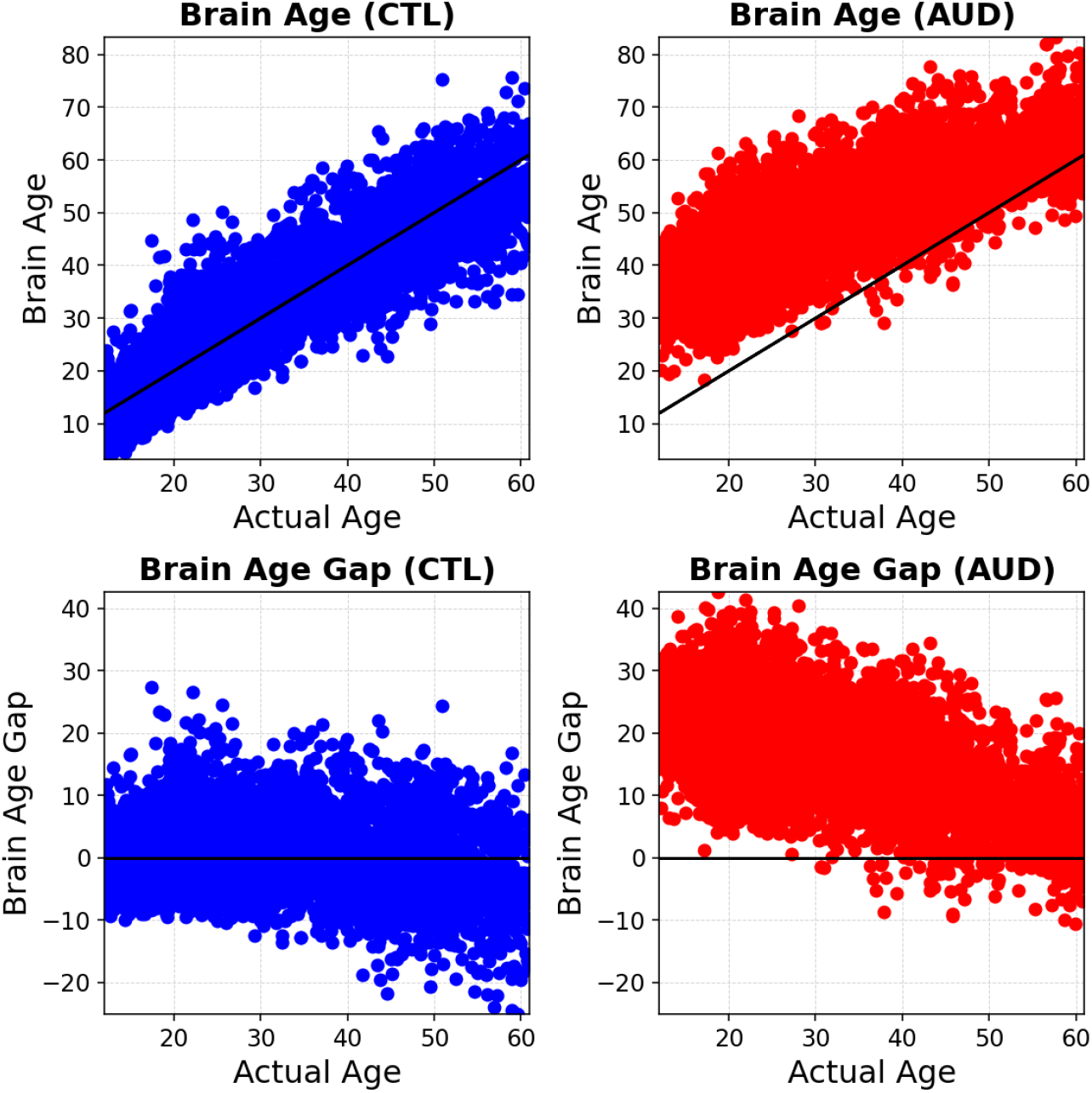
Distribution of (i) Brain Age against the Actual Age (top panels A and B) and (ii) Brain Age Gap against the Actual Age (bottom panels C and D) in the Control group (left panels A and C) and the AUD group (right panels B and D). The individual values (in blue dots for CTL and in red dots for AUD) above the reference lines in the top panels (brain age) and bottom panels (brain age gap) represent increased brain age and brain age gap, respectively, relative to chronological age.

Mean values of Actual Age, Brain Age, and Brain Age Gap between the Control and AUD groups are shown in **Fig. 4** for different age groups and sexes. In the full sample (Panel A in Fig. 4), the AUD group shows a 17.96-year increase in brain age (BAG=17.96 years) compared with control participants, suggesting accelerated brain aging in individuals with a lifetime history of AUD. Further, the AUD group had higher brain age and a larger brain age gap in each age group (Panels B-G), while the difference decreased with increasing actual age. That is, the lower the actual age, the higher the brain age and the larger the brain age gap. In both males and females (Panels H & I), the AUD group showed higher brain age and a larger brain age gap than the CTL group across different age groups. Bar plots comparing CTL versus AUD groups across different subgroups among males, females, and the full sample are shown in **Fig. 2S** (in Supplementary Materials). Group differences in brain age and brain age gap between AUD and CTL participants within each gender were similar to those in the full sample, indicating that males and females did not differ substantially.

**Figure 4.**
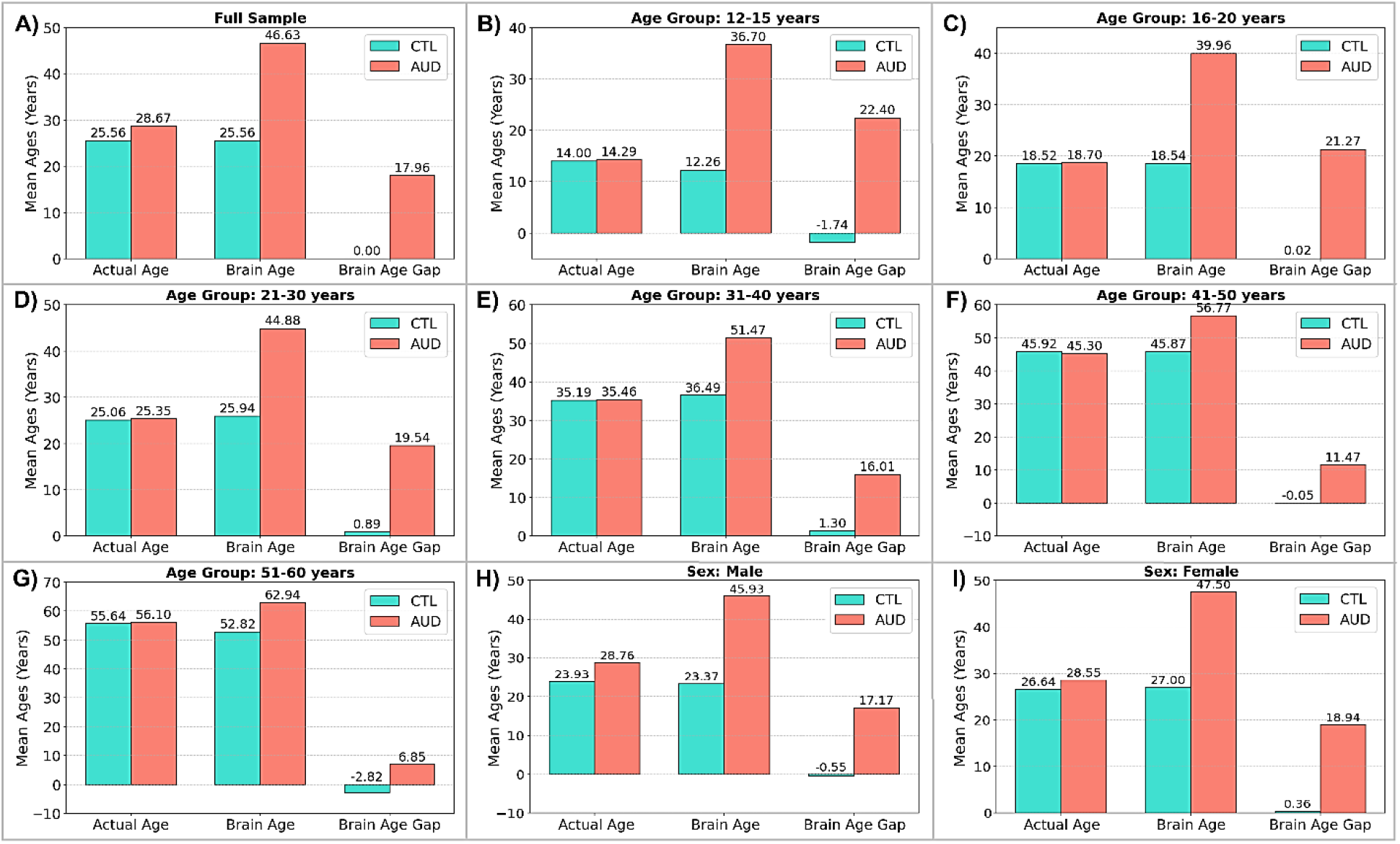
Mean values of Actual Age, Brain Age, and Brain Age Gap between the Control and AUD groups are shown for different age groups and sex: (A) full sample (ages 12-60 years), (B) adolescents (ages 12-15 years), (C) emerging young adults (ages 16-20 years), (D) early young adults (ages 21-30 years), (E) later young adults (31-40 years), (F) early midlife (41-50 years), (G) later midlife (51-60 years), (H) males, and (I) females.

Statistical comparisons of actual age, brain age, and brain age gap between the AUD and CTL groups within each age group and sex are shown in **Table 2**. Within each age group and sex, the AUD group showed significantly higher brain age and brain age gap. Notably, the difference decreased as the actual age increased. In terms of actual age, AUD individuals were older than CTL individuals in the full sample (mean difference = 3.11 years) and in age categories up to 30 years, as well as within males and females. There was no significant difference in actual age in the 31-40 years (mean difference = 0.27 years) and 51-60 years (mean difference = 0.46 years) age categories. Conversely, the CTL group was older than the AUD group in the 41-50 years category (mean difference = 0.62 years).

**Table 2.** Comparison of age variables between the Control and AUD groups. The mean (M), standard deviation (SD), t-value (t), and p-value for each comparison are shown for each age group and for the All-Ages group (ages 12-60). Significant p-values are marked with asterisks, and p-values that remain significant after Bonferroni correction for multiple testing are marked with ‘β’.

| **Age Measure** | **Sample** | **Mean (SD)** |  | **t-value** | **p-value** |
|  |  | **Control** | **AUD** |  |  |
|---|---|---|---|---|---|
| **Actual Age** | All-Ages | 25.56 (11.30) | 28.67 (11.20) | -18.08 | 0.0000***<sup>β</sup> |
|  | 12-15 years | 14.00 (1.22) | 14.29 (1.14) | -5.20 | 0.0000***<sup>β</sup> |
|  | 16-20 years | 18.52 (1.45) | 18.70 (1.42) | -3.99 | 0.0001***<sup>β</sup> |
|  | 21-30 years | 25.06 (2.78) | 25.35 (2.85) | -3.98 | 0.0001***<sup>β</sup> |
|  | 31-40 years | 35.19 (2.89) | 35.46 (2.88) | -2.25 | 0.0247* |
|  | 41-50 years | 45.92 (2.84) | 45.30 (2.87) | 4.13 | 0.0000***<sup>β</sup> |
|  | 51-60 years | 55.64 (2.91) | 56.10 (2.93) | -2.37 | 0.0178* |
|  | Male | 23.93 (10.12) | 28.76 (11.30) | -19.77 | 0.0000***<sup>β</sup> |
|  | Female | 26.64 (11.90) | 28.55 (11.07) | -7.81 | 0.0000***<sup>β</sup> |
| **Brain Age** | All-Ages | 25.56 (12.48) | 46.63 (9.13) | -126.88 | 0.0000***<sup>β</sup> |
|  | 12-15 years | 12.26 (3.90) | 36.70 (4.88) | -122.08 | 0.0000***<sup>β</sup> |
|  | 16-20 years | 18.54 (4.54) | 39.96 (5.61) | -137.46 | 0.0000***<sup>β</sup> |
|  | 21-30 years | 25.94 (5.58) | 44.88 (5.95) | -125.76 | 0.0000***<sup>β</sup> |
|  | 31-40 years | 36.49 (6.96) | 51.47 (6.30) | -54.27 | 0.0000***<sup>β</sup> |
|  | 41-50 years | 45.87 (8.18) | 56.77 (6.81) | -28.11 | 0.0000***<sup>β</sup> |
|  | 51-60 years | 52.82 (8.31) | 62.94 (6.24) | -21.04 | 0.0000***<sup>β</sup> |
|  | Male | 23.37 (11.02) | 45.93 (9.17) | -100.57 | 0.0000***<sup>β</sup> |
|  | Female | 27.00 (13.15) | 47.50 (8.99) | -83.77 | 0.0000***<sup>β</sup> |
| **Brain Age Gap** | All-Ages | 0.00 (5.28) | 17.96 (7.11) | -186.63 | 0.0000***<sup>β</sup> |
|  | 12-15 years | -1.74 (3.58) | 22.40 (4.74) | -127.97 | 0.0000***<sup>β</sup> |
|  | 16-20 years | 0.02 (4.09) | 21.27 (5.46) | -144.94 | 0.0000***<sup>β</sup> |
|  | 21-30 years | 0.89 (4.83) | 19.54 (5.69) | -134.54 | 0.0000***<sup>β</sup> |
|  | 31-40 years | 1.30 (6.41) | 16.01 (6.30) | -54.89 | 0.0000***<sup>β</sup> |
|  | 41-50 years | -0.05 (7.71) | 11.47 (6.74) | -30.76 | 0.0000***<sup>β</sup> |
|  | 51-60 years | -2.82 (8.26) | 6.85 (6.18) | -20.23 | 0.0000***<sup>β</sup> |
|  | Male | -0.55 (4.94) | 17.17 (7.21) | -122.71 | 0.0000***<sup>β</sup> |
|  | Female | 0.36 (5.46) | 18.94 (6.85) | -142.70 | 0.0000***<sup>β</sup> |

\* p<0.05 (significant at 5% level); \*\* p<0.01 (significant at 1% level); \*\*\* p<0.001 (significant at 0.1% level);
<sup>β</sup> Significant after implementing Bonferroni correction for multiple comparisons

### 3.2. Top Significant Features that Contributed to Brain Age Prediction

**Fig. 5** shows the bar plot (left panel) and the violin plot (right panel) of the top 20 variables representing feature importance based on SHAP values. These include 10 vertical channels and 10 horizontal channels across all regions (frontal, central, parietal, temporal, and occipital), representing multiple frequency bands: delta (4 variables), low theta (3 variables), high theta (2 variables), high alpha (5 variables), low beta (3 variables), high beta (1 variable), and gamma (2 variables). However, the top 20 variables did not include the low-alpha and mid-beta bands.

**Figure 5.**
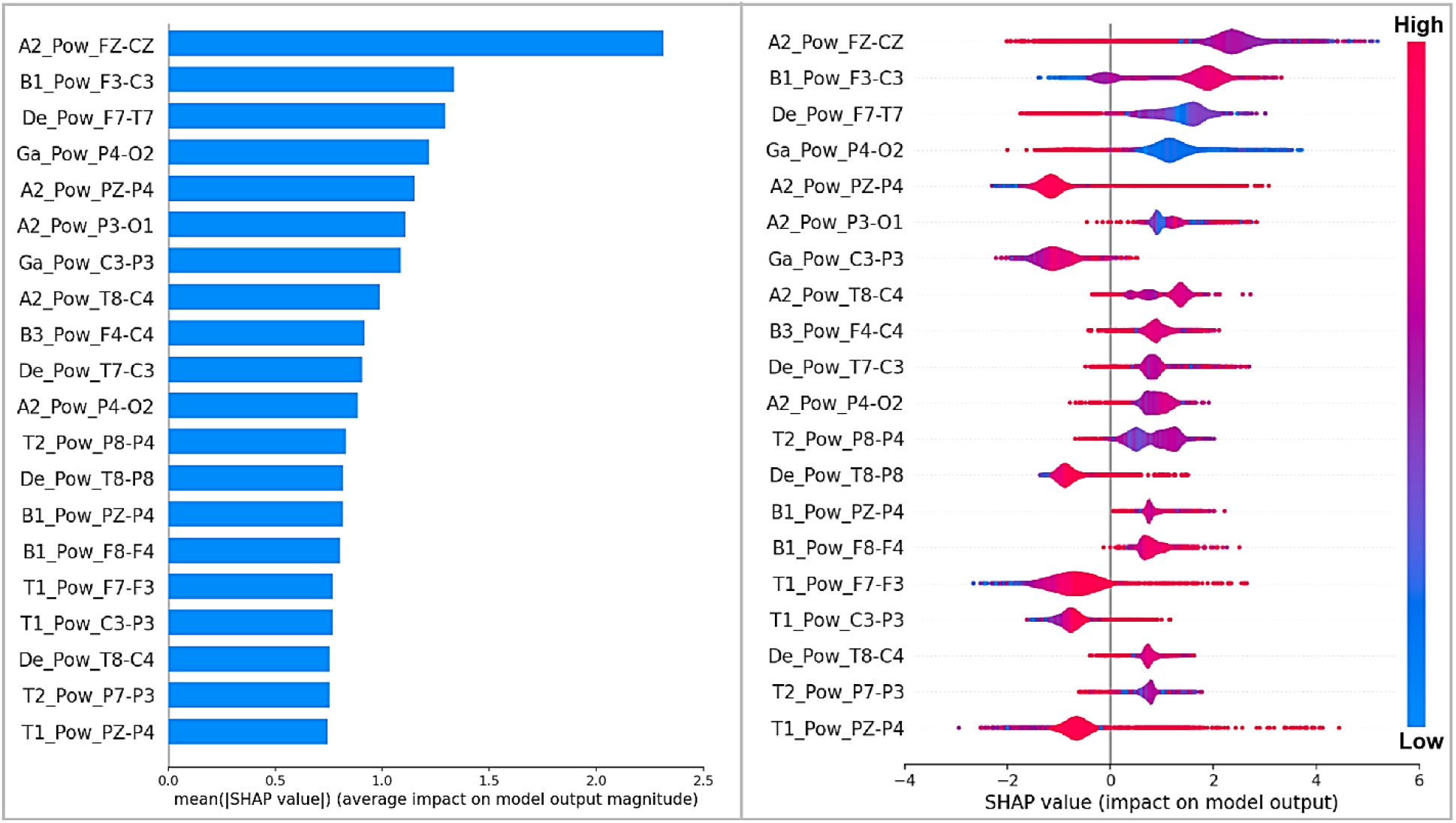
Feature importance based on SHAP values is shown in a bar plot (left panel) and a violin plot (right panel). Details of these key features are available in Table 3 below.

**Table 3.** The top twenty variables, arranged based on SHAP values, are listed. Statistically significant features between the CTL and AUD groups are marked with asterisks and bold font, and those that survived Bonferroni correction for multiple comparisons are marked with ‘β’.

| **Feature** | **Description** | **SHAP Value** | **Control** |  | **AUD** |  | **t-value** | **p-value** |
|  |  |  | Mean | SD | Mean | **SD** |  |  |
|---|---|---|---|---|---|---|---|---|
| **A2_Pow_FZ-CZ** | Alpha2 power at FZ-CZ | 2.31 | 1.30 | 0.48 | 1.27 | 0.43 | 3.74 | **0.0002\*\*\*<sup>β</sup>** |
| **B1_Pow_F3-C3** | Beta1 power at F3-C3 | 1.34 | -0.79 | 0.49 | -0.75 | 0.47 | -6.43 | **0.0000\*\*\*<sup>β</sup>** |
| **De_Pow_F7-T7** | Delta power at F7-T7 | 1.29 | 1.14 | 0.51 | 1.12 | 0.47 | 3.48 | **0.0005\*\*\*<sup>β</sup>** |
| **Ga_Pow_P4-O2** | Gamma power at P4-O2 | 1.22 | 1.25 | 0.48 | 1.22 | 0.45 | 4.74 | **0.0000\*\*\*<sup>β</sup>** |
| **A2_Pow_PZ-P4** | Alpha2 power at PZ-P4 | 1.15 | 1.22 | 0.43 | 1.27 | 0.42 | -8.47 | **0.0000\*\*\*<sup>β</sup>** |
| **A2_Pow_P3-O1** | Alpha2 power at P3-O1 | 1.11 | 2.10 | 0.50 | 2.08 | 0.46 | 3.66 | **0.0002\*\*\*<sup>β</sup>** |
| **Ga_Pow_C3-P3** | Gamma power at C3-P3 | 1.09 | 2.13 | 0.60 | 2.12 | 0.57 | 0.80 | 0.4244 |
| **A2_Pow_T8-C4** | Alpha2 power at T8-C4 | 0.99 | 1.69 | 0.65 | 1.69 | 0.59 | -0.34 | 0.7354 |
| **B3_Pow_F4-C4** | Beta3 power at F4-C4 | 0.92 | 2.04 | 0.71 | 2.04 | 0.68 | -0.05 | 0.9622 |
| **De_Pow_T7-C3** | Delta power at T7-C3 | 0.91 | 1.92 | 0.45 | 1.90 | 0.42 | 3.51 | **0.0004\*\*\*<sup>β</sup>** |
| **A2_Pow_P4-O2** | Alpha2 power at P4-O2 | 0.89 | 2.13 | 0.55 | 2.09 | 0.51 | 4.37 | **0.0000\*\*\*<sup>β</sup>** |
| **T2_Pow_P8-P4** | Theta2 power at P8-P4 | 0.83 | 1.98 | 0.51 | 1.95 | 0.46 | 3.85 | **0.0001\*\*\*<sup>β</sup>** |
| **De_Pow_T8-P8** | Delta power at T8-P8 | 0.82 | 1.47 | 0.41 | 1.49 | 0.39 | -3.68 | **0.0002\*\*\*<sup>β</sup>** |
| **B1_Pow_PZ-P4** | Beta1 power at PZ-P4 | 0.81 | 2.14 | 0.73 | 2.16 | 0.68 | -1.76 | 0.0788 |
| **B1_Pow_F8-F4** | Beta1 power at F8-F4 | 0.80 | 2.15 | 0.68 | 2.16 | 0.64 | -1.06 | 0.2883 |
| **T1_Pow_F7-F3** | Theta1 power at F7-F3 | 0.77 | 1.46 | 0.44 | 1.48 | 0.43 | -3.98 | **0.0001\*\*\*<sup>β</sup>** |
| **T1_Pow_C3-P3** | Theta1 power at C3-P3 | 0.77 | 1.38 | 0.42 | 1.42 | 0.40 | -5.58 | **0.0000\*\*\*<sup>β</sup>** |
| **De_Pow_T8-C4** | Delta power at T8-C4 | 0.75 | 2.00 | 0.50 | 1.99 | 0.47 | 0.88 | 0.3815 |
| **T2_Pow_P7-P3** | Theta2 power at P7-P3 | 0.75 | 2.06 | 0.50 | 2.04 | 0.46 | 3.26 | **0.0011\*\*<sup>β</sup>** |
| **T1_Pow_PZ-P4** | Theta1 power at PZ-P4 | 0.74 | 1.12 | 0.49 | 1.18 | 0.48 | -7.49 | **0.0000\*\*\*<sup>β</sup>** |

\* p<0.05 (significant at 5% level); \*\* p<0.01 (significant at 1% level); \*\*\* p<0.001 (significant at 0.1% level); <sup>β</sup> Significant after implementing Bonferroni correction for multiple comparisons

Statistical comparisons of the SHAP values of the top 20 variables of importance between CTL and AUD groups are shown in **Table 3**. Of these 20 variables, 14 had highly significant SHAP values between the groups after Bonferroni correction for multiple comparisons. Although all 20 variables contributed to the brain age prediction model, 6 did not differ significantly between the CTL and AUD groups.

### 3.3. Correlation of Age Measures with Demographic and Clinical Variables

Correlations of the age measures (actual age, brain age, and brain age gap) with demographic (sex) and clinical variables (FHD and maximum number of lifetime SUD symptoms for different substances) are shown in **Fig. 6** and **Table 1S** (Supplementary materials). The correlations that reached either a medium (r = 0.2–0.3, marked with ++) or large effect size (r >0.3, marked with +++) are termed as “significant”, based on the effect size classification by Hemphill (2003). Correlations between age variables and the key variables in the full sample (ages 12-60) are:

i. <u>Controls</u>: none were significant;
ii. <u>AUD group</u>: AA and BA were significantly correlated with alcohol and cocaine symptom count; and
iii. <u>Total Sample (Control + AUD)</u>: (a) BA and BAG were significantly correlated with family history density (FHD) and cannabis symptom count; (b) AA, BA, and BAG were significantly correlated with alcohol symptom count; and (c) AA and BA were significantly correlated with cocaine symptom count.

**Fig. 6.**
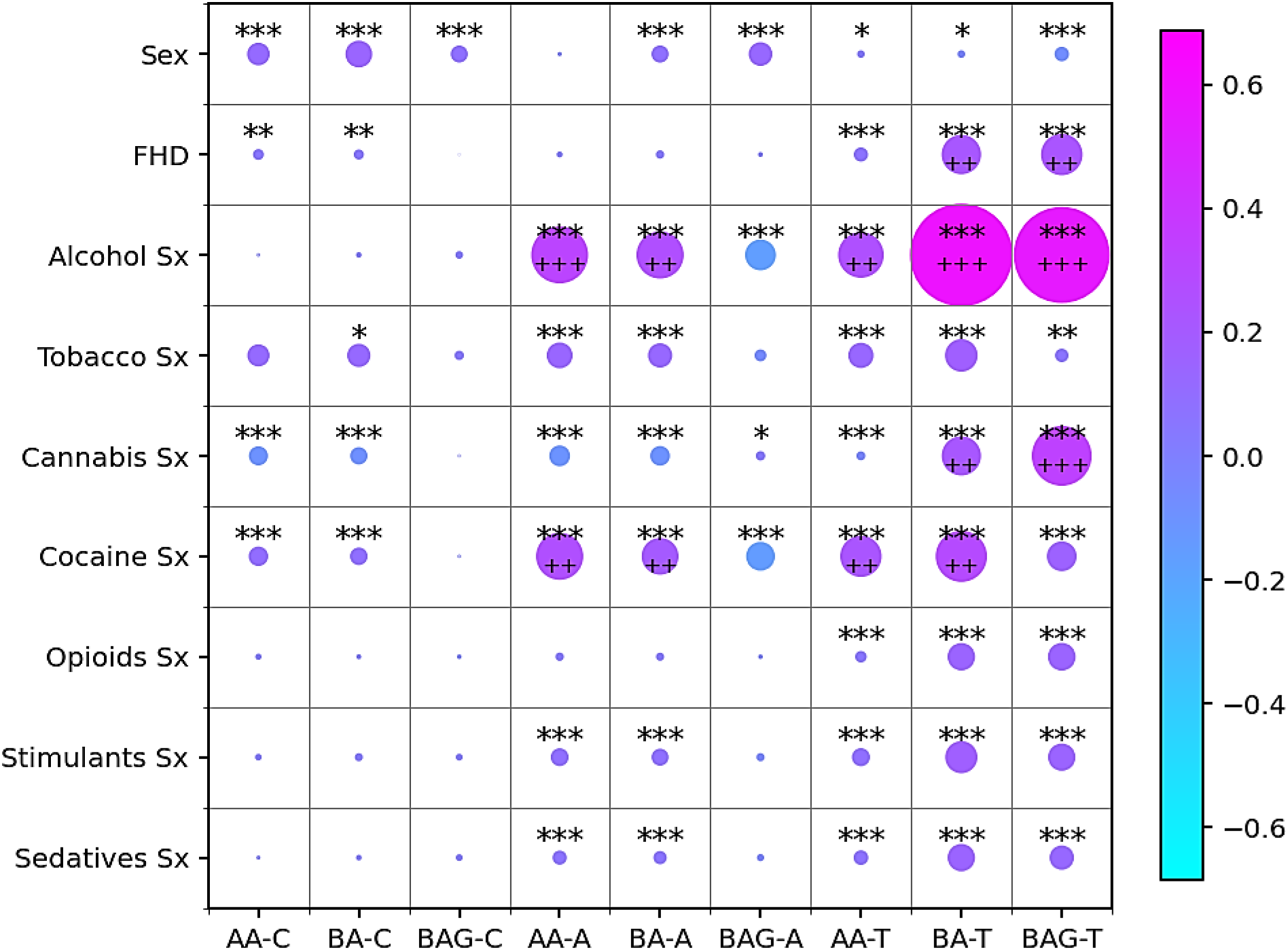
Graphical representation of correlations between brain age measures and demographic and clinical variables. The size and color of the circle in each cell represent the r-values, and the asterisks indicate significance after Bonferroni correction for multiple testing (i.e., * p < 0.05; ** p < 0.01; and *** p < 0.001). The r-values of 0.20–0.30 and >0.30 are marked with the signs ‘++’ and ‘+++’, respectively. See Table 3 for the actual r-values. *Abbreviations:* FHD – Family History Density; Sx – Symptom Counts of DSM-5 substance use disorder; AA – Actual Age; BA – Brain Age; BAG – Brain Age Gap; C – Control group; A – AUD group; T – Total (both AUD and CTL groups).

### 3.4. Correlations of Age Measures with FHD across Different Age Groups

Correlations of the age measures with FHD across different age groups are shown in **Fig. 7** and **Table 2S** (Supplementary materials). Correlations between age variables and FHD in the full sample (ages 12-60) and across age groups are:

i. Controls: not significant;
ii. AUD group: not significant; and
iii. Total Sample (Control + AUD): Significant correlations were observed in (a) the all-ages (12-60) group as well as in the 12-15 through 31-40 age groups for BA; and (b) the all-ages (12-60) group as well as in the 12-15 through 21-30 age groups for BAG.

**Fig. 7.**
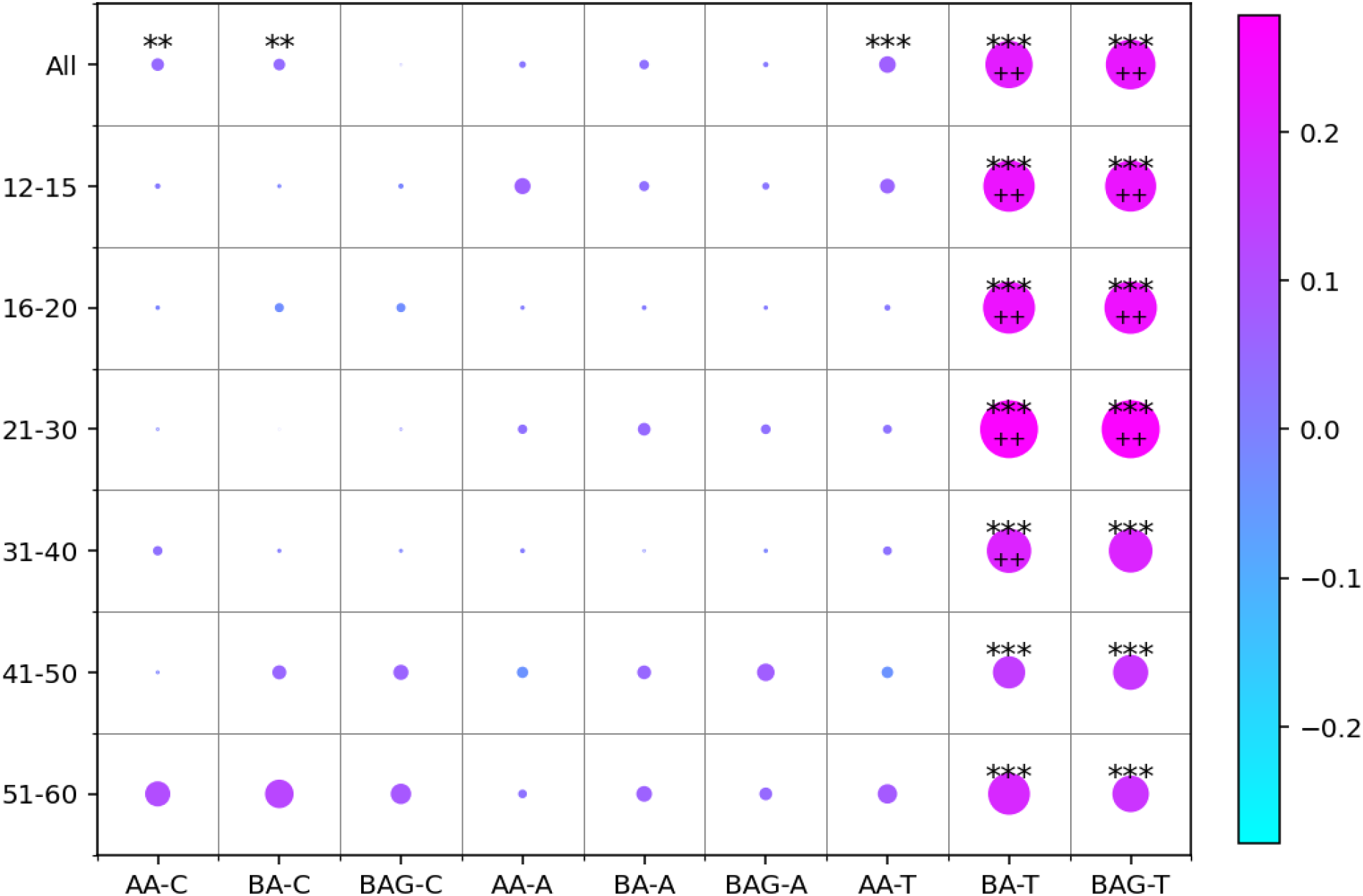
Graphical representation of correlations between age measures and the FHD variable for various age groups. The size and color of the circle in each cell represent the r-values, and the asterisks indicate significance after Bonferroni correction for multiple testing (i.e., *p<0.05; **p<0.01; and ***p<0.001). The r-values of 0.20 – 0.30 and >0.30 are marked with the signs ‘++’ and ‘+++’ respectively. Abbreviations: AA – Actual Age; BA – Brain Age; BAG – Brain Age Gap; C – Control group; A – AUD group; T – Total (both AUD and CTL groups).

### 3.5. Correlation of Age Measures with Lifetime AUD Symptoms across the Age Groups

Correlations of age measures with lifetime AUD symptoms across different age groups are shown in **Fig. 8** and **Table 3S**. Correlations between age variables and lifetime AUD symptom count in the full sample (ages 12-60) and across age groups:

i. Controls: not significant;
ii. AUD group: AA and BA were significant for the all-ages (12-60) group; and
iii. Total Sample (Control + AUD): AA was significant only in the all-ages (12-60) group, whereas BA and BAG were significant in each of the age groups, including all ages (12-60). Notably, correlation strength decreased with age. In other words, the older the group, the smaller the correlation coefficient.

**Fig. 8.**
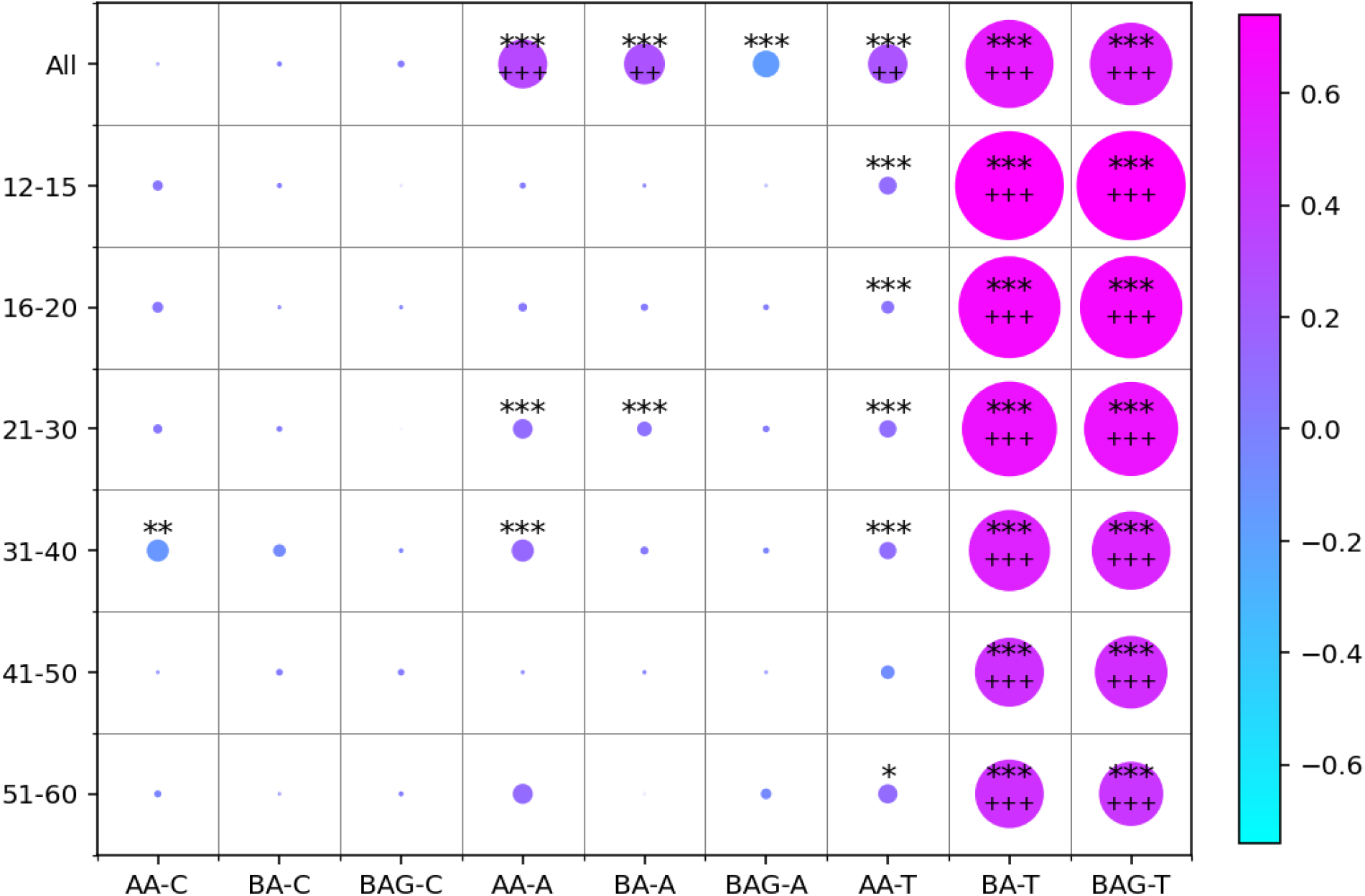
Graphical representation of correlations between age measures and lifetime maximum symptom counts of AUD across different age groups. The size and color of the circle in each cell represent the r-values, and the asterisks indicate significance after Bonferroni correction for multiple testing (i.e., *p<0.05; **p<0.01; and ***p<0.001). The r-values of 0.20 – 0.30 and >0.30 are marked with the signs ‘++’ and ‘+++’ respectively. Abbreviations: AA – Actual Age; BA – Brain Age; BAG – Brain Age Gap; C – Control group; A – AUD group; T – Total (both AUD and CTL groups).

### 3.6. Correlation of Age Measures with Concurrent AUD Symptoms across Age Groups

Correlations of age measures with concurrent AUD symptoms across different age groups are shown in **Fig. 9** and **Table 4S**. In the full sample (All), the AUD group showed significant correlations with medium-to-large effect sizes. Correlations between age variables and concurrent AUD symptom count in the full sample (ages 12-60) and across age groups:

i. Controls: not significant;
ii. AUD group: AA was significant for the all-ages (12-60) group and 16-20 age groups, whereas BA was significant only in the all-ages (12-60) group; and
iii. Total Sample (Control + AUD): AA was significant for the all-ages (12-60) group and the 16-20 age groups; BA and BAG were significant in all but the 12-15 age group. Notably, correlation strength peaked in the 21-30 age group and gradually decreased with age.

**Fig. 9.**
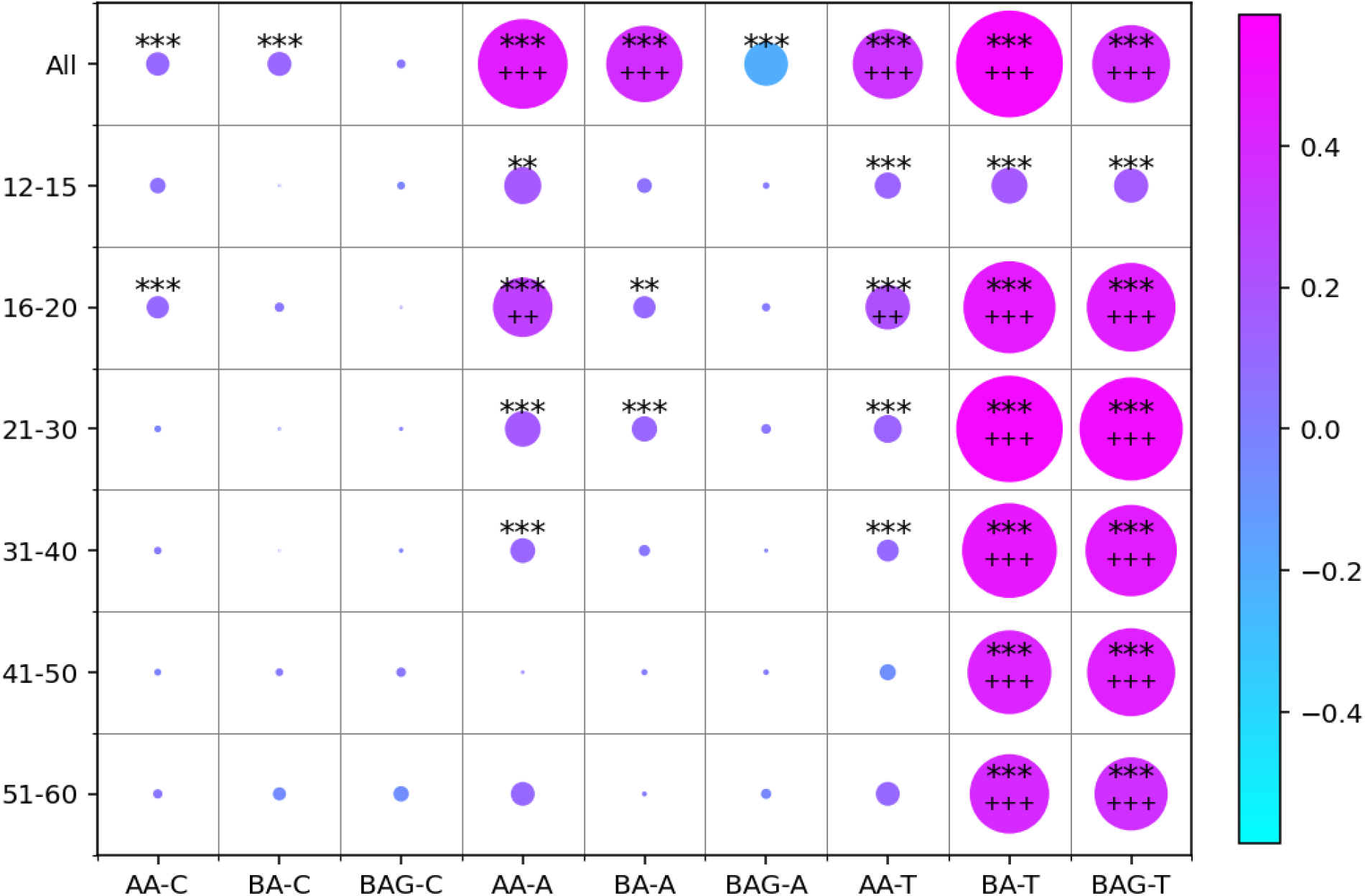
Graphical representation of correlations between brain age measures and concurrent AUD-Sx for various age groups. The size and color of the circle in each cell represent the r-values, while the asterisks indicate significance after Bonferroni correction for multiple testing (i.e., *p<0.05; **p<0.01; and ***p<0.001). The r-values of 0.20 – 0.30 and >0.30 are marked with the signs ‘++’ and ‘+++’ respectively. Abbreviations: AA – Actual Age; BA – Brain Age; BAG – Brain Age Gap; C – Control group; A – AUD group; T – Total (both AUD and CTL groups).

## 4. Discussion

This study estimated brain age in individuals with a lifetime history of AUD, relative to control individuals without any past history of AUD, using a large dataset of bipolar EEG power from 17,159 recordings and 7,861 individuals of the COGA consortium. The major findings of the study are the following: (i) Brain age and brain age gap were significantly higher in AUD individuals than in controls across ages 12 through 60 [**Figs. 3 & 4**; **Table 2**]; (ii) These group differences in age measures between AUD and CTL were more pronounced at younger ages than at older ages in both males and females. No significant gender differences were observed [**Fig. 2S**]; (iii) The top 20 variables that contributed to brain age prediction represented all scalp regions and multiple frequency bands except the low-alpha and mid-beta bands [**Fig. 5**], and the SHAP values of most of these variables (14 of 20) were significantly different between the CTL and AUD [**Table 3**]; and (iv) Correlational analyses revealed very interesting associations of age measures with (a) demographic and clinical variables [**Fig. 6** and **Table 1S**]; (b) family history density across different age groups [**Fig. 7** and **Table 2S**]; (c) lifetime AUD symptoms across different age groups [**Fig. 8** and **Table 3S**]; and (d) concurrent AUD symptoms across different age groups [**Fig. 9** and **Table 4S**]. These major findings are discussed below.

### 4.1. Comparison of Brain Age and Brain Age Gap across the Groups

Our findings showed that brain age and brain age gap were significantly higher in AUD individuals than in controls across age 60, while these differences were more pronounced at younger ages than at older ages [**Figs. 3 & 4** and **Table 2**]. These results are in line with previous neuroimaging studies that have reported accelerated brain aging in users of alcohol (Ning et al., 2020; Tomasi et al., 2021; Angebrandt et al., 2022; Bostrand et al., 2022; Funk-White et al., 2023; Scheffler et al., 2024) and other substances (Ning et al., 2020; Beheshti, 2023; Scheffler et al., 2024). In general, EEG abnormalities in AUD individuals and those with a family history of AUD have been well established (Porjesz & Begleiter, 1985, 1991, 1993; Rangaswamy et al., 2002; Rangaswamy et al., 2003; Rangaswamy et al., 2004; Porjesz et al., 2005; Rangaswamy & Porjesz, 2014; Kamarajan & Porjesz, 2015). Although many studies have also used EEG methods to estimate brain age (Ishii et al., 2017; Al Zoubi et al., 2018; Hembara & Vakorin, 2022; Khayretdinova et al., 2022; Kounios et al., 2024), to our knowledge, no studies have specifically examined individuals with AUD or other SUD. According to Bachi et al. (2017), addiction-induced accelerated aging, which happens when biological age outpaces chronological age, is associated with cognitive decline due to premature accumulation of amyloid in these individuals. To support this claim, the authors describe pathophysiological processes that may hasten aging and its relevance to addiction, including oxidative stress and cellular aging, neuroinflammation, decline in brain volume and cognitive function, and early onset of cardiac, cerebrovascular, kidney, and liver disease (Bachi et al., 2017). This explanation also aligns with the long-held theory of *alcohol-induced premature aging of the central nervous system* (Fitzhugh et al., 1965; Kish & Cheney, 1969; Jones & Parsons, 1971; Blusewicz et al., 1977; Bertera & Parsons, 1978; Leber & Parsons, 1982).

It is also possible that a variety of pathophysiological processes common to both addiction and the biological aging processes may have contributed to accelerated brain aging in those with a lifetime history of alcohol use disorders, especially among adults. A recent review of multimodal neuroimaging of alcohol-related brain impairments reports that acute alcohol effects include regionally specific changes in cerebral blood flow and metabolism, perturbations in sensory processing and cognitive control networks, and rapid modulation of dopaminergic, GABAergic, glutamatergic, and opioid signaling, with transient neuroimmune changes (Ferrando, 2026). On the other hand, chronic alcohol exposure is associated with macro- and microstructural injury, large-scale network reorganization, and persistent molecular abnormalities in reward, salience, and executive control circuits, with links to craving severity and relapse risk, including heterogeneous neuroimmune findings and reduced synaptic integrity (Ferrando, 2026). Further, adolescent alcohol use was found to be associated with deviations in cortical and white-matter maturation and altered task-related brain responses, with potential lasting effects on connectivity and cognition (Ferrando, 2026).

Interestingly and intriguingly, our findings show that the brain age gap, which is the difference between brain age and chronological age, is relatively higher among the younger age groups compared to older age groups of AUD individuals: 22.40, 21.27, and 19.54 years for the age groups 12-15, 16-20, and 21-30 years, respectively, compared to 16.01, 11.47, and 6.85 years for the age groups 31-40 years, 41-50 years, and 51-60 years, respectively [**Fig. 4**]. This suggests that the acceleration in brain age slowed (and the brain age gap narrowed) in individuals with a lifetime history of AUD as they aged. It could also suggest that the impact of lifetime alcohol use and AUD diagnosis on the electrophysiological measure, bipolar EEG power, which was used to compute brain age, was stronger at younger ages compared to relatively older ages. It may also mean that alcohol consumption may have impacted the developing brain more severely than in older counterparts. Although the studies comparing age groups within the AUD individuals, our recent study analyzing the resting EEG in non-AUD participants found age-related changes in spectral power across the lifespan in bipolar (Chorlian et al., 2026a) as well as monopolar data (Chorlian et al., 2026b). Another recent study reported similar age-related changes in EEG power across the lifespan (Hashemi et al., 2016). On the other hand, an EEG study that compared younger and older AUD individuals reported that EEG abnormality was significantly more during early start of alcohol use in the teens and early twenties, which was accompanied by a considerably greater risk of alcohol-induced brain damage than after age 25 (Johannesson et al., 1982). This finding supports our results that accelerated brain aging was more evident at younger ages than at older ages.

It is also possible that those with a history of AUD may have had a higher family history density of substance use and possible pre-existing neurophysiological aberrations that are more expressed during childhood and adolescence than in adulthood and beyond. For example, event-related potential (ERP) studies on high-risk individuals showed that the reduction in P300 amplitudes was more evident at younger ages, and it tapers off during development as they age from childhood through adolescence to adulthood (Hill et al., 1999; Carlson & Iacono, 2008).

Another study reported that reduced N2 and P3 amplitudes and delayed N2 latencies were seen in currently abstinent AUD individuals compared to social drinkers and nondrinkers, attributing the ERP abnormalities to possible family history of alcoholism in the AUD group. However, more studies are needed to confirm age-specific effects on brain age. In contrast, our findings showed that brain age differences between AUD and control individuals were similar in both sexes, suggesting no sex differences [**Panels H & I** in **Fig. 4**; and **Fig. 2S**]. Although electrophysiological studies in general have reported differences based on sex or gender (see reviews: Porjesz et al. (2005); Rangaswamy and Porjesz (2014); Kamarajan and Porjesz (2015)), it is possible that brain age based on bipolar resting EEG did not differ between males and females, as evident from recent work that the trajectories of bipolar EEG power were similar across males and females (Chorlian et al., 2026a).

### 4.2. Features that Contributed to Brain Age Prediction

Our results also showed that the model identified 20 features that contributed to brain age prediction. These include 10 vertical channels and 10 horizontal channels across all regions, representing multiple frequency bands except the low-alpha and mid-beta bands [**Fig. 5**]. Of these 20 variables, 14 had highly significant SHAP values between the CTL and AUD groups after Bonferroni correction for multiple comparisons, and 6 of them did not differ significantly between the groups [**Table 3**]. Spectral representation of these significant variables was, four in alpha 2 (FZ-CZ, PZ-P4, P3-O1, P4-O2), three in delta (F7-T7, T7-C3, T8-P8), three in theta 1 (F7-F3, C3-P3, PZ-P4), two in theta 2 (P8-P4, P7-P3), and one each for beta 1 (F3-C3) and gamma bands (P4-O2). Although brain age is a composite score estimated for each individual based on the cumulative effects of all variables included in the model, the top features indicate the importance of their contribution to the estimate in order. For instance, high alpha at the fronto-central midline (FZ-CZ) ranks first with a SHAP value of 2.31, while all others are below 2. In addition, three high-alpha channels in the parietal and occipital regions (PZ-P4, P3-O1, P4-O2) that were statistically significant between the AUD and control groups were in the list, indicating the contribution of high alpha to brain age estimation and group discrimination. AUD individuals showed decreased high-alpha power at FZ-CZ, P3-O1, and P4-O2, and increased power at PZ-P4. Similar to our results, some studies have reported lower alpha power in AUD individuals (Begleiter & Platz, 1972; Propping et al., 1981; Ehlers & Phillips, 2007) as well as in their offspring (Finn & Justus, 1999), although other studies did not find the same results (Pollock et al., 1992; Enoch et al., 1999).

For the delta band, our findings showed decreased power at F7-T7 and T7-C3, but increased power at T8-P8 in AUD individuals. While the findings are mixed in the literature, few of the studies reported that AUD individuals showed increased delta power compared with the healthy control group (Saletu-Zyhlarz et al., 2004; Son et al., 2015). In the low-theta band, increased power was observed in all three locations, which was confirmed by some of the other studies in the full theta band (Rangaswamy et al., 2003; Saletu-Zyhlarz et al., 2004), reflecting potential abnormality in cortical information processing and excitation-inhibition homeostasis (Rangaswamy et al., 2003). In contrast, our results show decreased power in the high-theta band in both channels, similar to a finding from another study (Coutin-Churchman et al., 2006).

Finally, the low beta power was slightly higher (less negative) in the AUD group, in line with the findings from the literature (Rangaswamy et al., 2002; Coutin-Churchman et al., 2006). In general, aberrations in resting EEG in AUD individuals have been interpreted as a state of cortical hyperexcitability (Rangaswamy et al., 2002; Coutin-Churchman et al., 2006), although more studies using large datasets across the lifespan comparing AUD individuals with healthy controls are warranted to confirm the findings.

### 4.3. Correlations of Age Measures with Other Variables

#### 4.3.1. Correlation of Age Measures with Demographic and Clinical Variables

Major findings regarding the correlation of age measures with demographic and clinical variables [**Fig. 6** and **Table 1S**] marked with moderate (++) or large effect (+++) in the full sample (ages 12-60) are: (i) in the control group, none of the age variables were significantly correlated with the key variables; (ii) in the AUD group, actual age and brain age showed significant positive correlations with alcohol and cocaine symptom counts; and (ii) in the total sample consisting of both control and AUD groups, (a) brain age and brain age gap showed significant positive correlations with FHD and cannabis symptom count, (b) all three age measures (actual age, brain age, and brain age gap) showed significant positive correlations with alcohol symptom count, and (c) actual age and brain age showed significant positive correlations with cocaine symptom counts. Understandably, none of these correlations were significant with moderate or large effect sizes, as these variables are mostly relevant to the AUD group, which showed significant effects on some variables and in specific age groups. On the other hand, significant effects for FHD, alcohol, cannabis, and cocaine could be attributable to both AUD-specific effects and the larger sample size with the addition of the control group. Interestingly, sex was not significant for any of these correlations between the age measures and other key measures, suggesting that the observed correlations were not sex-specific and attributable to both sexes. Further, symptom counts of tobacco, opioids, stimulants, and sedatives were not significant in any group or in the full sample.

In the AUD sample, actual age (r=0.3181) and brain age (r=0.2617) were positively correlated with alcohol symptoms with significant effects, followed by cocaine symptoms with actual age (r=0.2610) and brain age (r=0.2006). This means that the higher the age and brain age of the AUD individuals, the higher the symptom counts for alcohol and cocaine. In other words, alcohol and cocaine significantly impacted brain age in AUD individuals. While the findings on alcohol symptoms support the theory of alcohol-induced premature aging of the central nervous system (Leber & Parsons, 1982), accelerated brain aging due to cocaine has also been reported by previous studies (Ersche et al., 2013; Beheshti, 2023). Further, in the total sample, alcohol symptoms showed the strongest effect for brain age (r=0.5861) and brain age gap (r=0.5475), followed by correlations of cannabis symptoms with brain age gap (r=0.3355) and brain age (r=0.2152), and by correlations of cocaine symptoms with brain age (r=0.2855), suggesting that substance-induced accelerated brain aging was maximal for alcohol use followed by cannabis and cocaine use. This finding also supports the long-held concept that alcohol causes neurotoxicity and brain damage, leading to accelerated brain aging, impaired brain health, and decline in neurocognitive functioning (Leber & Parsons, 1982; Crews, 2008; Sachdeva et al., 2016; Sullivan & Pfefferbaum, 2023; Wolfe et al., 2023). Recent studies also show structural and functional impairments, including accelerated brain aging, due to misuse of cannabis (Prashad & Filbey, 2017; Burggren et al., 2019; Lorenzetti et al., 2024; Gowin et al., 2025; Myran et al., 2025) and cocaine (De Oliveira et al., 2009; Ersche et al., 2013; Vonmoos et al., 2014; Beheshti, 2023). Lastly, the finding that a positive correlation of family history density of AUD with brain age and brain age gap is important and is discussed separately in the next section.

#### 4.3.2. Correlations of Age Measures with FHD across Different Age Groups

Correlation of age measures with FHD across different age groups [**Fig. 7** and **Table 2S**] revealed the following: (i) neither within the control group nor within the AUD group, the age variables were significantly correlated with FHD in any of the age groups or in the full sample; and (ii) in the total sample with AUD and control participants, FHD showed positive correlations with (a) brain age in age groups 12-15 through 31-40 and in all-ages (12-60), and (b) brain and brain age gap in age groups 12-15 through 21-30 and in all-ages (12-60). This indicates that family history showed its impact on brain age measures until age 30 or 40, beyond which the effect diminishes, regardless of personal history of AUD. This is an important finding showing that individuals with higher FHD (i.e., more family members with an AUD diagnosis) had more accelerated brain age regardless of their personal history of AUD diagnosis. There is strong, consistent evidence showing structural and functional impairments of brain function from electrophysiological (Begleiter et al., 1984; Ehlers & Schuckit, 1990, 1991; Porjesz & Begleiter, 1991; Begleiter et al., 1995; Finn & Justus, 1999; Hill et al., 1999; Iacono et al., 2002; Rangaswamy et al., 2004; Porjesz et al., 2005; Fein & Chang, 2008; Rangaswamy & Porjesz, 2014; Kamarajan & Porjesz, 2015) and neuroimaging studies (Cservenka et al., 2012; Kareken et al., 2013; Cservenka, 2016; Filippi et al., 2019; Cservenka & Azma, 2025). It is also possible, as seen in our findings, that the effect of family history on brain aging diminishes with age as they reach their 30s and 40s, as there is evidence that the structural and/or functional differences observed during development diminish with age in individuals with a family history of alcohol or substance use disorders (Holla et al., 2019). Lastly, it should also be pointed out that the correlations did not achieve a significant effect size within the control and AUD groups, possibly due to relatively smaller sample sizes of the individual groups compared to the combined sample.

#### 4.3.3. Correlation of Age Measures with Lifetime AUD Symptoms across the Age Groups

Correlation of age measures with lifetime maximum AUD symptom count across different age groups [**Fig. 8** and **Table 3S**] showed the following: (i) in the control group, none of the age variables were significantly correlated with lifetime AUD symptom count within any of the age groups; (ii) in the AUD group, actual age and brain age were significant only in the all-ages group (12-60); and (iii) in the total sample (Control + AUD), actual age was significant only in all ages (12-60), whereas brain age and brain age gap were significant in each of the age groups, including the all-ages group (12-60). Notably, correlation strength decreased with increasing age from the 12-15 age group through the 51-60 age group. It is a very interesting finding that both brain age and brain age gap showed the highest correlation with lifetime AUD symptoms within the12-15 age group, and the effect gradually decreased as age increased during the lifespan (from 16-20 through 51-60). It is also possible that those with a lifetime AUD diagnosis may have higher FHD and vice versa. Therefore, it is quite plausible that these correlational effects of lifetime AUD symptoms could have been influenced by the FHD of AUD, which also had a stronger effect at younger ages and gradually diminished as age advanced (as we mentioned in the previous section). This finding also explains our results that the brain age gap (brain age − actual age) of AUD participants was highest in the youngest age group and the difference gradually diminished in the older age group (bar plots in **Fig. 4**). Therefore, this finding may be explained by the possibility that both FHD and lifetime AUD diagnosis exerted their potentiated impact on brain age, and this impact was strongest in younger ages during the phase of neurodevelopment, during which the brain is more vulnerable to the effects of alcohol as well as to the risk conferred by the family history of AUD as discussed in the previous sections.

Although electrophysiological studies on brain age are rare, brain imaging studies have reported a higher brain age gap or accelerated brain age in individuals with AUD (Tomasi et al., 2021; Bostrand et al., 2022; Scheffler et al., 2024). Although we have not come across any studies on individuals at risk for AUD, our previous study on a small group of high-risk individuals with higher FHD of AUD (N=30) found a slightly higher brain age gap (1.08 months) compared to the low-risk group (Kamarajan et al., 2024). More studies are needed to confirm the findings of association between brain age and FHD.

#### 4.3.4. Correlation of Age Measures with Concurrent AUD Symptoms across Age Groups

Correlation of age measures with concurrent AUD symptom count across different age groups [**Fig. 9** and **Table 4S**] showed the following: (i) in the control group, none of the age variables were significantly correlated with concurrent AUD symptom counts within any of the age groups; (ii) in AUD group, actual age was significant for the all-ages (12-60) and 16-20 age groups, whereas brain age was significant only in the all-ages (12-60) group; and (iii) in the total sample (Control + AUD), actual age was significant for the all-ages (12-60) and 16-20 age group, whereas brain age and brain age group were significant in all but the 12-15 age group.

Correlation strength peaked in the 21-30 age group and gradually decreased with age. Notably, brain age showed a significant correlation in the AUD group only in the all-ages (12-60) group, possibly because the effect of personal history of AUD was smaller and therefore required a larger sample to manifest. On the other hand, both brain age and brain age gap were significant in all age groups except the 12-15 group, during which alcohol use and AUD are possibly less prevalent compared to older age groups, as many adolescents in this age range may have been in their initial phases of alcohol consumption. Among the age groups, the strength of correlation between brain age measures and concurrent alcohol symptom counts showed a significant effect in the 16-20 age group and peaked in the 21-30 age group but started gradually diminishing until age 51-60. This suggests that alcohol misuse is possibly highest during age 21-30, contributing to a maximal acceleration of brain age in this age group. The gradual reduction in correlation strength in the older age groups could also be primarily due to two factors: (i) alcohol consumption (quantity/frequency) may have also been gradually reduced after 30 years of age; (ii) the effect of FHD on brain age is higher during younger ages, and the effect gradually decreases as the individuals age. It is possible that there could be a dose-dependent impact of alcohol use on the brain and cognition as reported by previous studies (Jaaskelainen et al., 2000; Meda et al., 2009; Eckstrand et al., 2012; Angebrandt et al., 2022). A partial impact on this gradual decline in the AUD-brain age association across age groups could be that, as we noted in the previous section, the structural and/or functional differences observed in younger ages during development diminish with age in individuals with a family history of alcohol or substance use disorders (Holla et al., 2019). Taken together, it is understandable that both personal and family history of AUD, in addition to the potentiating effect of FHD, contribute to the differences in brain age across the age groups.

### 4.4. Limitations of the Current Study and Suggestions for Future Research

While the current study has elicited very important findings related to brain age in individuals with a lifetime history of AUD using large datasets from the COGA study, there are some limitations to be acknowledged so that future studies may address them in their scope. First, although the sample is considerably large, using 17,159 EEG assessments collected from 7,861 participants, the sample density heavily leaned toward younger age groups, with sparse density in older age groups (**Fig. 1S** in the Supplementary section). Second, longitudinal trajectories of bipolar EEG power across age for males and females in the AUD and Control groups could have explained brain age differences between groups in a better light. Third, topographic plots of EEG power by group (AUD vs. Control), sex (male vs. female), and age group would also have helped explain findings related to brain age alterations in the AUD across age groups. Lastly, although many key variables have been explored in this preliminary analysis, analysis of additional variables will help answer many complex questions regarding the association of brain age with those measures (e.g., polygenic scores, neurocognitive scores, other clinical/personality measures of internalizing/externalizing spectrum, and family and social environment). Besides addressing these limitations, future studies may also examine brain age using this and other novel electrophysiological measures derived from resting-state and task-related data to further confirm and extend these findings. We believe future research from our team and others will address these limitations and advance research on brain age, an important neural biomarker with significant clinical implications for diagnosis and treatment.

## 5. Conclusions

The current study aimed to estimate brain age in individuals with a lifetime diagnosis of AUD, in comparison to a group of healthy individuals without a history of AUD, using a large dataset on EEG bipolar power. Results showed that individuals with AUD had accelerated brain age, with an increase of 17.96 years in brain age relative to their actual age. Brain age was more pronounced in younger age groups and gradually diminished in older age groups. Further, brain age measures showed significant correlations with family history density as well as with symptom counts of alcohol, cannabis, and cocaine, especially in the full sample. Additionally, correlational analysis revealed potentiated effects of alcohol use as well as family history of AUD on brain age measures, which were more prominent in younger age groups. These findings suggest that individuals with a lifetime history of AUD, potentiated or contributed to by their family history of AUD, manifest accelerated brain aging coupled with cognitive impairments and compromised brain health. Brain age may serve as a promising clinical biomarker to detect neurocognitive health and decline not only in AUD or SUD but also in many other psychiatric and neurological disorders.

## Data Availability

All data produced in the present study are available upon reasonable request to the authors.

## Acknowledgements

The Collaborative Study on the Genetics of Alcoholism (COGA), Principal Investigators B. Porjesz, V. Hesselbrock, A. Agrawal; Scientific Director, A. Agrawal; Translational Director, D. Dick, includes nine different centers: University of Connecticut (V. Hesselbrock); Indiana University (H.J. Edenberg, T. Foroud, Y. Liu, M.H. Plawecki); University of Iowa Carver College of Medicine (A. Andersen, S. Kuperman); SUNY Downstate Health Sciences University (B. Porjesz, J. Meyers); Washington University in St. Louis (L. Bierut, A. Agrawal, S. Hartz); University of California at San Diego (M. Schuckit); Rutgers University (D. Dick, R. Hart, J. Salvatore, J. Tischfield); The Children’s Hospital of Philadelphia, University of Pennsylvania (L. Almasy); Icahn School of Medicine at Mount Sinai (A. Goate, P. Slesinger); and Howard University (D. Scott). Other COGA collaborators include: M. Hesselbrock, K. Manning (University of Connecticut); D. Lai, J. Nurnberger Jr., L. Wetherill, A. Miller, X. Xuei, (Indiana University); J. Kramer (University of Iowa), G. Chan (University of Iowa; University of Connecticut); C. Kamarajan, A. Pandey, D.B. Chorlian, P. Barr, S. Kinreich, G. Pandey, Z. Neale, C. Chatzinakos, J. Zhang, S. Saenz deViteri, A. Bingly (SUNY Downstate); G. Pathak (Icahn School of Medicine at Mount Sinai); A. Anokhin, K. Bucholz, F. Dong, A. Hatoum, E. Johnson, J. Rice, S. Saccone (Washington University); F. Aliev, Z. Pang, S. Kuo, S. Brislin, (Rutgers University). We continue to be inspired by our memories of Henri Begleiter and Theodore Reich, founding PI and Co-PI of COGA, and also owe a debt of gratitude to other past organizers of COGA, including Ting-Kai Li, P. Michael Conneally, Raymond Crowe, and Wendy Reich, for their critical contributions. This national collaborative study is supported by NIH Grant U10AA008401 from the National Institute on Alcohol Abuse and Alcoholism (NIAAA) and the National Institute on Drug Abuse (NIDA).

## Supplementary Materials

**Fig. 1S.**
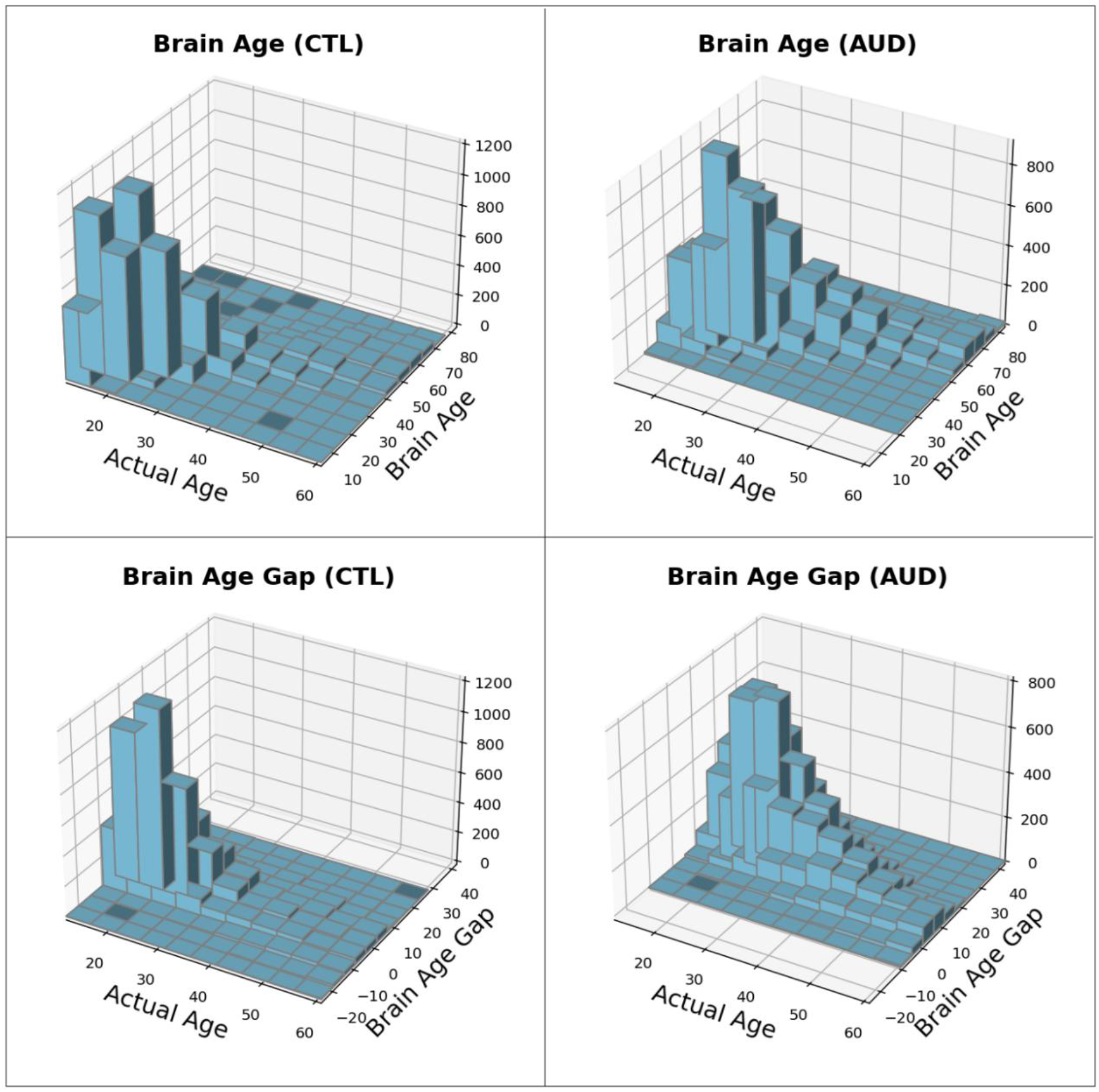
Three-dimensional bar plots showing the distribution of Brain Age (y-axis in top panels) and Brain Age Gap (y-axis in bottom panels) against Actual Age (x-axis on all panels) in the Control (left panels) and AUD (right panels) groups. The vertical z-axis represents the frequency counts of data points in terms of the number of available assessments.

**Fig. 2S.**
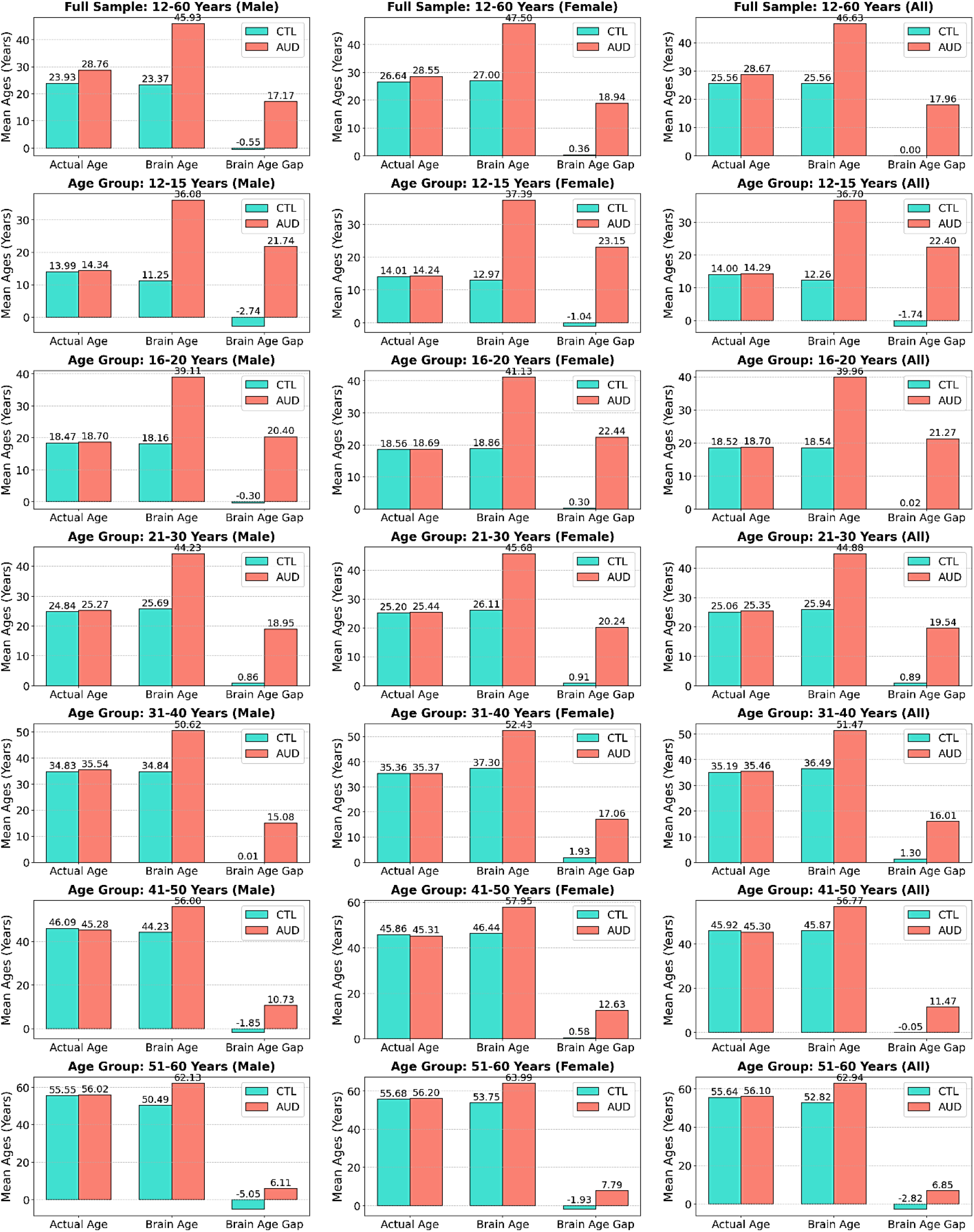
Mean values of Actual Age, Brain Age, and Brain Age Gap between the Control and AUD groups are shown for males (left panels), females (middle panels), and the full sample (right panels) across each age group (panels in each row).

**Table 1S.** Correlations between demographic and clinical variables and the age measures (Actual Age, Brain Age, and Brain Age Gap) within the Control, AUD, and full sample are shown. The asterisks indicate significance after Bonferroni correction for multiple testing (i.e., *p<0.05; **p<0.01; and ***p<0.001). The r-values of 0.20–0.30 and >0.30 are highlighted in bold and marked with ‘++’ and ‘+++’ to indicate medium and high effect sizes, respectively.

| **Variable** | **Control** |  |  | **AUD** |  |  | **Full Sample** |  |  |
|  | **AA** | **BA** | **BAG** | **AA** | **BA** | **BAG** | **AA** | **BA** | **BAG** |
|---|---|---|---|---|---|---|---|---|---|
| **Sex** | 0.1173<br>*** | 0.1421<br>*** | 0.0846<br>*** | -0.0090* | 0.0853<br>*** | 0.1236<br>*** | 0.0286<br>* | -0.0291<br>* | -0.0697<br>*** |
| **FHD** | 0.0484<br>** | 0.0439<br>** | 0.0011 | 0.0196* | 0.0338* | 0.0131* | 0.0680<br>*** | **0.2161<br>\*\*\*++** | **0.2280<br>\*\*\*++** |
| **Alcohol Sx** | 0.0052 | 0.0172 | 0.0295 | **0.3181<br>\*\*\*+++** | **0.2617<br>\*\*\*++** | -0.1652<br>*** | **0.2523<br>\*\*\*++** | **0.5861<br>\*\*\*+++** | **0.5475<br>\*\*\*+++** |
| **Tobacco Sx** | 0.1147 | 0.1212<br>* | 0.0391 | 0.1364<br>*** | 0.1272<br>*** | -0.0546* | 0.1332<br>*** | 0.1757<br>*** | 0.0634<br>** |
| **Cannabis Sx** | -0.0966<br>*** | -0.0862<br>*** | 0.0032 | -0.1069<br>*** | -0.1001<br>*** | 0.0398<br>* | -0.0371<br>*** | **0.2152<br>\*\*\*++** | **0.3355<br>\*\*\*+++** |
| **Cocaine Sx** | 0.0990<br>*** | 0.0878<br>*** | -0.0045 | **0.2610<br>\*\*\*++** | **0.2006<br>\*\*\*++** | -0.1536<br>*** | **0.2269<br>\*\*\*++** | **0.2855<br>\*\*\*++** | 0.1590<br>*** |
| **Opioids Sx** | 0.0209 | 0.0140 | -0.0117 | 0.0338* | 0.0325* | -0.0115* | 0.0523<br>*** | 0.1459<br>*** | 0.1473<br>*** |
| **Stimulants Sx** | 0.0237 | 0.0319 | 0.0247 | 0.0896<br>*** | 0.0846<br>*** | -0.0326* | 0.0907<br>*** | 0.1732<br>*** | 0.1451<br>*** |
| **Sedatives Sx** | 0.0083 | 0.0179 | 0.0246 | 0.0679<br>*** | 0.0625<br>*** | -0.0268* | 0.0708<br>*** | 0.1455<br>*** | 0.1275<br>*** |

AA – Actual Age; BA – Brain Age; BAG – Brain Age Gap; \* p<0.05 (significant at 5% level); \*\* p<0.01 (significant at 1% level); \*\*\* p<0.0001 (significant at 0.01% level); ++ medium effect size (r = 0.2 – 0.3); +++ high effect size (r = >0.3)

**Table 2S.** Correlations between family history density (FHD) and the age measures (Actual Age, Brain Age, and Brain Age Gap) across different age groups within the Control, AUD, and full sample (All-Ages) are shown. The asterisks indicate significance after Bonferroni correction for multiple testing (i.e., *p<0.05; **p<0.01; and ***p<0.001). The r-values of 0.20–0.30 and >0.30 are highlighted in bold and marked with ‘++’ and ‘+++’ to indicate medium and high effect sizes, respectively.

| **Age Group** | **Control** |  |  | **AUD** |  |  | **Full Sample** |  |  |
|  | **AA** | **BA** | **BAG** | **AA** | **BA** | **BAG** | **AA** | **BA** | **BAG** |
|---|---|---|---|---|---|---|---|---|---|
| **All-Ages** | 0.0484 ** | 0.0439 ** | 0.0011 | 0.0196 | 0.0338 | 0.0131 | 0.0680 *** | **0.2161 \*\*\*++** | **0.2280 \*\*\*++** |
| **12-15 Years** | 0.0138 | -0.0073 | -0.0126 | 0.0655 | 0.0362 | 0.0218 | 0.0589 | **0.2359 \*\*\*++** | **0.2343 \*\*\*++** |
| **16-20 Years** | -0.0095 | -0.0313 | -0.0313 | 0.0084 | 0.0106 | 0.0087 | 0.0163 | **0.2388 \*\*\*++** | **0.2411 \*\*\*++** |
| **21-30 Years** | -0.0041 | 0.0004 | 0.0029 | 0.0327 | 0.0489 | 0.0347 | 0.0303 | **0.2676 \*\*\*++** | **0.2684 \*\*\*++** |
| **31-40 Years** | 0.0330 | 0.0076 | -0.0065 | 0.0108 | -0.0034 | -0.0084 | 0.0299 | **0.2021 \*\*\*++** | 0.1986 *** |
| **41-50 Years** | -0.0056 | 0.0554 | 0.0608 | -0.0423 | 0.0540 | 0.0725 | -0.0434 | 0.1436 *** | 0.1572 *** |
| **51-60 Years** | 0.1092 | 0.1255 | 0.0864 | 0.0294 | 0.0632 | 0.0492 | 0.0813 | 0.1898 *** | 0.1642 *** |

AA – Actual Age; BA – Brain Age; BAG – Brain Age Gap; \* p<0.05 (significant at 5% level); \*\* p<0.01 (significant at 1% level); \*\*\* p<0.0001 (significant at 0.01% level); ++ medium effect size (r = 0.2 – 0.3); +++ high effect size (r = >0.3)

**Table 3S.** Correlations between lifetime maximum AUD symptom counts and the age measures (Actual Age, Brain Age, and Brain Age Gap) across different age groups within the Control, AUD, and full sample (All-Ages) are shown. The asterisks indicate significance after Bonferroni correction for multiple testing (i.e., *p<0.05; **p<0.01; and ***p<0.001). The r-values of 0.20–0.30 and >0.30 are highlighted in bold and marked with ‘++’ and ‘+++’ to indicate medium and high effect sizes, respectively.

| **Age Group** | **Control** |  |  | **AUD** |  |  | **Full Sample** |  |  |
|  | **AA** | **BA** | **BAG** | **AA** | **BA** | **BAG** | **AA** | **BA** | **BAG** |
|---|---|---|---|---|---|---|---|---|---|
| **All-Ages** | 0.0052 | 0.0172 | 0.0295 | **0.3181<br>\*\*\*+++** | **0.2617<br>\*\*\*++** | -0.1652<br>*** | **0.2523<br>\*\*\*++** | **0.5861<br>\*\*\*+++** | **0.5475<br>\*\*\*+++** |
| **12-15 Years** | 0.0525 | 0.0175 | 0.0013 | 0.0243 | 0.0097 | 0.0042 | 0.1043<br>*** | **0.7277<br>\*\*\*+++** | **0.7301<br>\*\*\*+++** |
| **16-20 Years** | 0.0569 | 0.0087 | -0.0105 | 0.0418 | 0.0324 | 0.0224 | 0.0703<br>*** | **0.6805<br>\*\*\*+++** | **0.6838<br>\*\*\*+++** |
| **21-30 Years** | 0.0454 | 0.0223 | -0.0004 | 0.1170<br>*** | 0.0833<br>*** | 0.0285 | 0.1012<br>*** | **0.6328<br>\*\*\*+++** | **0.6274<br>\*\*\*+++** |
| **31-40 Years** | -0.1336<br>** | -0.0685 | -0.0141 | 0.1346<br>*** | 0.0376 | -0.0239 | 0.1005<br>*** | **0.5383<br>\*\*\*+++** | **0.5204<br>\*\*\*+++** |
| **41-50 Years** | 0.0076 | 0.0280 | 0.0269 | 0.0097 | 0.0109 | 0.0069 | -0.0761 | **0.4550<br>\*\*\*+++** | **0.4799<br>\*\*\*+++** |
| **51-60 Years** | -0.0304 | 0.0058 | 0.0165 | 0.1195 | 0.0012 | -0.0554 | 0.1138<br>* | **0.4522<br>\*\*\*+++** | **0.4227<br>\*\*\*+++** |

AA – Actual Age; BA – Brain Age; BAG – Brain Age Gap; \* p<0.05 (significant at 5% level); \*\* p<0.01 (significant at 1% level); \*\*\* p<0.0001 (significant at 0.01% level); ++ medium effect size (r = 0.2 – 0.3); +++ high effect size (r = >0.3)

**Table 4S.** Correlations between concurrent maximum AUD symptom counts and the age measures (Actual Age, Brain Age, and Brain Age Gap) across different age groups within the Control, AUD, and full sample (All-Ages) are shown. The asterisks indicate significance after Bonferroni correction for multiple testing (i.e., *p<0.05; **p<0.01; and ***p<0.001). The r-values of 0.20–0.30 and >0.30 are highlighted in bold and marked with ‘++’ and ‘+++’ to indicate medium and high effect sizes, respectively.

| **Age Group** | **Control** |  |  | **AUD** |  |  | **Full Sample** |  |  |
|  | **AA** | **BA** | **BAG** | **AA** | **BA** | **BAG** | **AA** | **BA** | **BAG** |
|---|---|---|---|---|---|---|---|---|---|
| **All-Ages** | 0.1072<br>*** | 0.1099<br>*** | 0.0326 | 0.4475<br>***+++ | 0.3794<br>***+++ | -0.2112<br>*** | 0.3467<br>***+++ | 0.5355<br>***+++ | 0.3862<br>***+++ |
| **12-15 Years** | 0.0672 | -0.0024 | -0.0266 | 0.1770<br>** | 0.0626 | 0.0205 | 0.1211<br>*** | 0.1718<br>*** | 0.1624<br>*** |
| **16-20 Years** | 0.1014<br>*** | 0.0348 | 0.0029 | 0.2924<br>***++ | 0.1012<br>** | 0.0293 | 0.2157<br>***++ | 0.4598<br>***+++ | 0.4425<br>***+++ |
| **21-30 Years** | -0.0216 | -0.0039 | 0.0079 | 0.1699<br>*** | 0.1167<br>*** | 0.0368 | 0.1296<br>*** | 0.5336<br>***+++ | 0.5170<br>***+++ |
| **31-40 Years** | 0.0252 | 0.0017 | -0.0095 | 0.1144<br>*** | 0.0447 | -0.0077 | 0.0992<br>*** | 0.4733<br>***+++ | 0.4563<br>***+++ |
| **41-50 Years** | -0.0218 | 0.0260 | 0.0355 | 0.0053 | 0.0179 | 0.0156 | -0.0698 | 0.4174<br>***+++ | 0.4388<br>***+++ |
| **51-60 Years** | 0.0345 | -0.0541 | -0.0661 | 0.1092 | 0.0123 | -0.0392 | 0.1094 | 0.3946<br>***+++ | 0.3629<br>***+++ |

AA – Actual Age; BA – Brain Age; BAG – Brain Age Gap; \* p<0.05 (significant at 5% level); \*\* p<0.01 (significant at 1% level); \*\*\* p<0.0001 (significant at 0.01% level); ++ medium effect size (r = 0.2 – 0.3); +++ high effect size (r = >0.3)

